# Role of Ambient Temperature in Microneedle-Assisted Transdermal Drug Delivery

**DOI:** 10.64898/2026.12.11.26370243

**Authors:** Daniel Middleston, Wenbo Zhan

**Affiliations:** School of Engineering, University of Aberdeen, UK

**Author notes:** Corresponding author: Dr Wenbo Zhan, School of Engineering, University of Aberdeen, Aberdeen AB24 3UE, UK.

**Keywords:** Microneedle, Transdermal delivery, Temperature, Drug transport, Mathematical model

## Abstract

Microneedle-assisted transdermal drug delivery is a promising strategy for localised and systemic therapy, but the influence of ambient temperature on delivery remains poorly understood. In this study, a mechanistic modelling framework incorporating realistic skin anatomy investigates the effects of ambient temperature on microneedle-mediated delivery of drug-loaded nanocarriers. Simulations show that elevated temperature substantially alters the skin transport microenvironment by accelerating interstitial fluid flow and increasing tissue pressure. Temperature effects are strongly site-dependent. Increasing temperature generally reduces drug accumulation, exposure, and residence time in the viable epidermis and papillary dermis, whereas delivery in the reticular dermis exhibits nonlinear temperature dependence. Elevated temperature also significantly enhances systemic drug delivery. Mechanistic analysis indicates that these distinct thermal responses result from competition among multiple temperature-sensitive transport mechanisms governing nanocarrier and free-drug kinetics. These findings highlight ambient temperature as an important factor influencing microneedle-mediated transdermal drug delivery and provide insights into its effects on local and systemic drug distribution.

## 1. Introduction

Transdermal drug delivery has been widely adopted owing to its excellent patient compliance, convenience, and minimally invasive nature [1]. Consequently, it holds substantial promise for the treatment of diseases localised within or near the skin, including melanoma and breast cancer, as well as systemic disorders such as diabetes, and for vaccine administration [2]. Owing to the layered architecture of the skin, drugs delivered through conventional transdermal approaches must sequentially penetrate the stratum corneum and viable epidermis before reaching the papillary dermis, where the capillary networks provide a pathway for systemic absorption, while the remaining drug may further travel into the deeper reticular dermis. However, as the primary protective barrier of the body, the stratum corneum effectively restricts the penetration of most exogenous substances, including the majority of therapeutic agents [3]. Therefore, the development of delivery strategies capable of efficiently overcoming the stratum corneum barrier is critical for improving transdermal delivery efficacy.

Microneedles have emerged as a promising drug delivery system (DDS) to address this challenge [4,5]. By mechanically piercing the stratum corneum, microneedles enable the direct delivery of therapeutic agents into viable skin tissues. Beyond drug delivery, microneedle technologies have also been extended to minimally invasive biosensing applications, such as glucose monitoring using responsive hydrogel-based microneedle systems [6]. Among the various microneedle platforms, dissolving microneedles fabricated from water-soluble or biodegradable polymers are particularly attractive [7], as they enable drug deposition into the skin and can be engineered to support sustained drug release. Recent advances in microneedle design and formulation have enabled controlled and prolonged delivery of various therapeutic agents, including growth hormones, anti-inflammatory drugs and biological therapeutics [8–11]. More recently, studies have demonstrated that encapsulating drugs within nanocarriers [12], rather than directly incorporating free drugs into microneedles, can provide additional control over drug release and tissue distribution, potentially improving therapeutic outcomes.

The performance of microneedle-mediated drug delivery is influenced by various factors, including microneedle geometry, polymer composition, mechanical properties, drug physicochemical characteristics and nanocarrier properties [13–16]. These factors can affect drug deposition, release kinetics and subsequent transport within the skin. Notably, unlike many other drug delivery routes, microneedle-assisted transdermal delivery is also susceptible to external environmental conditions, as the skin surface and exposed portions of the delivery system exchange heat with the surroundings. Despite extensive efforts to optimise microneedle formulations, geometrical configurations, mechanical properties and release characteristics, the influence of environmental factors on drug delivery performance remains insufficiently understood. In particular, although ambient temperature plays an important role in regulating physiological and transport processes, its impact on microneedle-assisted transdermal drug delivery has received relatively limited attention.

Microneedle-assisted transdermal delivery involves a series of coupled transport processes governed by complex interactions between biological tissues, delivery systems, and environmental conditions. Such complexity makes it challenging to isolate and evaluate the contribution of individual factors experimentally, owing to substantial biological variability and limited reproducibility in vivo. In this context, mathematical modelling has become an increasingly powerful tool for mechanistic investigation [17,18]. By employing governing equations to quantitatively describe drug transport and tissue-DDS-environment interactions, mathematical models enable systematic evaluation of the impact of specific factors, either independently or in combination [19]. Previous modelling studies have determined the roles of drug metabolism and retention [20], receptor-mediated endocytosis [21], and matrix binding in hydrogel-based microneedle systems that undergo significant swelling [22]. Other numerical studies have examined the influence of transepidermal water loss, modulated by environmental parameters such as air velocity and relative humidity, on microneedle-assisted delivery [23,24]. Nevertheless, mathematical modelling studies have yet to systematically investigate the influence of ambient temperature on microneedle-mediated drug delivery.

In this study, a mathematical model is developed to investigate the impact of ambient temperature on the outcomes of microneedle-assisted transdermal delivery. The model is based on a multilayered skin structure with physiologically realistic anatomical thicknesses and incorporates the key transport and pharmacokinetic processes involved in delivery, including drug transfer from microneedles into skin tissues and blood compartments, interstitial fluid flow, protein binding, chemical and physical degradation, plasma clearance, and nanocarrier-mediated drug release. Temperature-dependent mechanisms considered in the model include blood perfusion, transepidermal water loss, fluid viscosity, drug diffusion, vascular permeability, and metabolic heat generation. Delivery performance is quantitatively evaluated using metrics directly derived from the predicted spatiotemporal drug concentrations within individual skin layers and systemic circulation compartments.

## 2. Materials and Methods

### 2.1. Mathematical model

#### 2.1.1. Fluid flow model

The viable skin layers are treated as porous media, within which interstitial fluid perfuses through the intercellular matrix and capillary networks are located in the papillary dermis. The incompressible interstitial fluid flow is governed by the mass equation and the momentum conservation equation, as

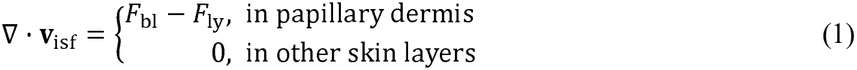

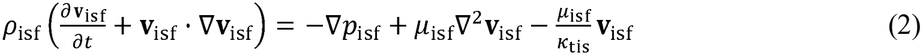

in which the density of the interstitial fluid is denoted by *ρ*_isf_, and µ_isf_ is its dynamic viscosity. For the interstitial fluid flow, *p*_isf_ represents the pressure and **V**_isf_ is the velocity. κ_tis_ is the Dacian permeability of the skin tissue, whose value is determined by microstructure and components of the permeability of the skin tissue, whose value is determined by microstructure and components of the specific skin layer. *t* is time. The plasma leakage from the blood capillaries to the papillary dermis, *F*_bl_, is described by Starling’s law, as

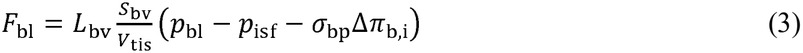

where *L*_bv_ is the hydraulic conductivity of the blood capillary walls, and *S*_bv_ denotes their surface area. *V*_tis_ is the tissue volume. *p*_bl_ stands for the pressure of the blood in the capillaries. σ_bp_ refers to the osmotic reflection coefficient of the proteins in the blood. Δ π_b,i_ is the osmotic pressure difference across the capillary walls. Similarly, the interstitial fluid loss to the lymphatics, *F*_ly_, is expressed by

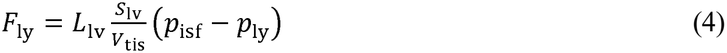

where *L*_lv_ denotes the hydraulic conductivity of the lymphatic vessel walls, and *S*_lv_ is the surface area. *p*_ly_ is the lymphatic pressure.

#### 2.1.2. Drug transport model

The processes involved in microneedle-assisted transdermal drug delivery are schematically shown in **Figure 1**. Nanocarriers are deposited from the microneedles into the skin tissue, where they release the free drug. The released drug may undergo biochemical and physical degradation within the skin tissue. Drug molecules that avoid elimination in the viable epidermis and papillary dermis may diffuse back into the microneedles. In the papillary dermis, free drug can also bind to proteins extravasated from the blood. In addition, nanocarriers and free drug can enter the tissue plasma in the papillary dermis and subsequently the systemic circulation through blood perfusion. Within the blood compartments, nanocarriers continuously release their payload, while the free drug may bind to plasma proteins. Both nanocarriers and free drug in the systemic circulation are also subject to plasma clearance.

**Figure 1.**
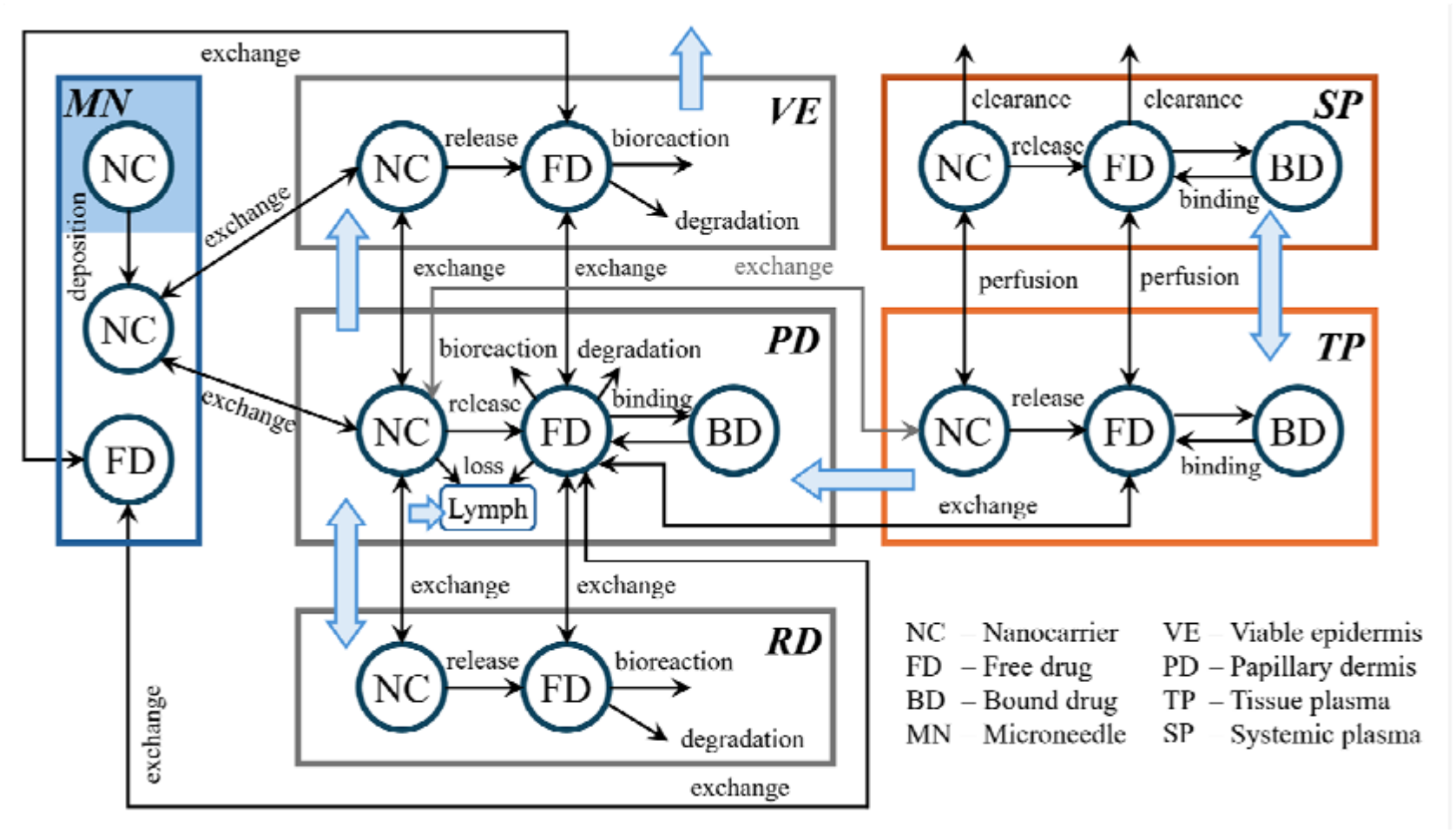
Schematic diagram of transdermal drug delivery processes and steps using a microneedle. The blue thick arrows represent the fluid transfer. The blue region represents the unhydrated microneedle domain, where nanocarriers are embedded, while the clear region stands for the hydrated phase of the microneedle.

Nanocarriers remain stable and intact before entering the skin tissue. The loaded nanocarriers are embedded in the microneedles and cannot move freely. Therefore, the concentration of loaded nanocarriers is determined by the deposition rate (), as

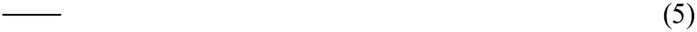

The concentration of deposited nanocarriers within the hydrated phase of the microneedle is determined by diffusion with the coefficient, as

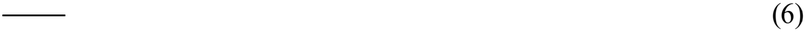

Similarly, the concentration of free drug,, within the microneedle’s hydrated phase is expressed as

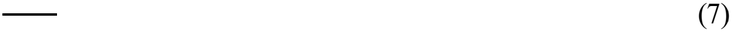

where is the diffusion coefficient of the free drug in the microneedle domain.

Obeying the principle of mass conservation, the concentrations of nanocarriers in the viable skin tissues can be calculated by

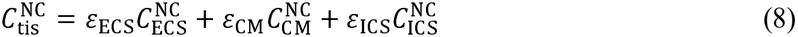

The subscripts ECS, CM, and ICS denote the extracellular space, cell membrane, and intracellular space, respectively. The superscript NC stands for the drug in the nanocarrier-encapsulated form. *ε* is the volume fraction, and *ε*_CM_ =1−*ε*_ECS_ − *ε*_ICS_.

The nanocarrier concentration in the tissue depends on the diffusive and convective transport in the extracellular space, drug release in the space inside and out of the cells, and drug loss to the tissue plasma and lymphatics, as

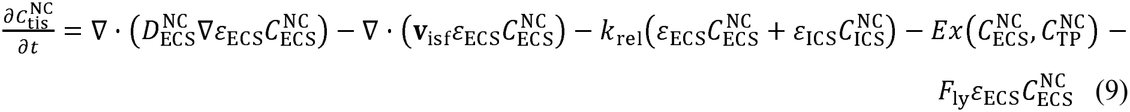

where 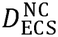 is the diffusion coefficient of nanocarriers in the tissue extracellular space. *k*_rel_ is the drug release rate from the nanocarriers. 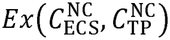 stands for the rate of nanocarriers transferring from the skin tissue to the tissue plasma, defined as

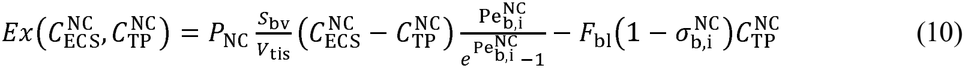

where 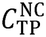 denotes the nanocarrier concentration in the tissue plasma. 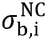 is the reflection coefficient of nanocarriers. *P*_NC_ is the vascular permeability of nanocarriers, depending on the local tissue. 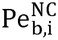 is the Péclet Number, defined as 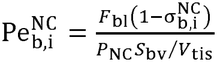.

Since the nanocarrier internalisation usually occurs on a much shorter time scale compared to drug transport in the skin tissue [25], it is assumed that the concentration of nanocarriers reaches dynamic equilibrium between the tissue compartments of the cell membrane and the extracellular space, as well as the intracellular space and the extracellular space, as 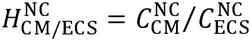, and 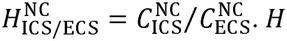 is the partition coefficient. No nanocarrier is eliminated or permanently sits on the cell membrane. Therefore, **Equation (9)** can be rewritten as

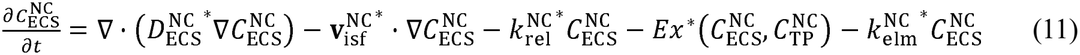

where 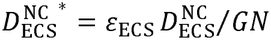 is the apparent nanocarrier diffusivity. 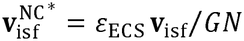 is the apparent interstitial fluid velocity in the context of nanocarrier transport. 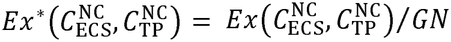 is the apparent nanocarrier transfer rate to the tissue plasma. 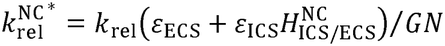 is the apparent drug release rate in terms of the nanocarrier transport. 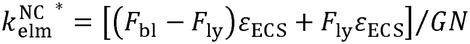 is the apparent nanocarrier elimination rate, consisting of the dilution of nanocarrier concentration due to plasma leakage and lymphatic drainage. 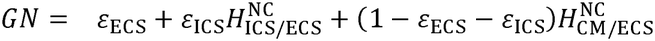 is defined by the tissue and nanocarrier properties.

Following the principle of mass conservation, the released drug concentrations in the skin tissues are written as

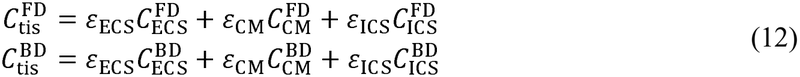

in which the superscripts FD and BD denote the drug in its free form and the form of binding to proteins, respectively.

The free drug concentration in the skin tissue is subject to the drug diffusive and convective transport, drug release in the intracellular and extracellular space, elimination due to reactions and non-reactive degradation, transfer to the tissue plasma, loss to the lymphatics, and binding to proteins, as

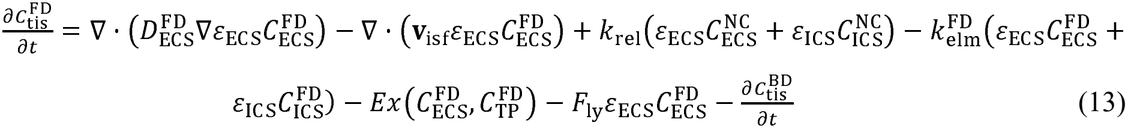

where 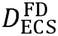 is the diffusivity of the free drug in the tissue extracellular space. 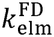 is the elimination rate of the free drug due to the combination of reaction and physical degradation. 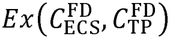 stands for the rate of free drug transferring from the skin tissue to the tissue plasma, using the same formulas as in **Equation (10)** with the properties and concentrations specific to the free drug.

Due to the small time scale of free drug internalisation compared to that of drug transport, dynamic equilibrium is assumed to be reached between the free drug concentration in the cell membrane and the extracellular space [26,27], and the intracellular and extracellular space, as 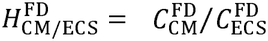, and 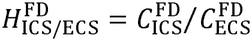. The two-way process of drug binding to proteins also occurs in a smaller time window than that of drug transport. The bound drug concentrations are assumed to be linearly correlated with the free drug concentration [26,27], as *K*^BD/FD^ = *C*^BD^/*C*^FD^. No drug is eliminated or permanently binds to the cell membrane. Therefore, **Equation (13)** can be simplified as

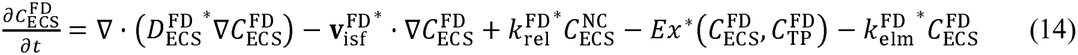

where 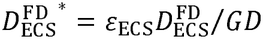 is the apparent diffusivity of free drug. 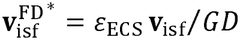 is the apparent interstitial fluid velocity in the context of free drug transport.

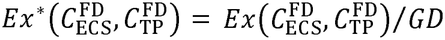 is the apparent transfer rate of free drug to the tissue plasma. 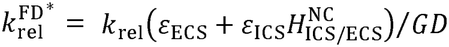is the apparent drug release in terms of free drug transport. 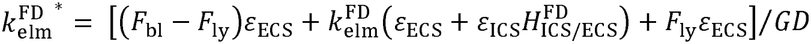 is the apparent elimination rate of free drug. 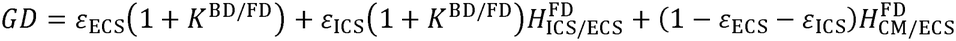 is subject to the properties of skin tissue and free drug.

Nanocarrier concentration in the tissue plasma 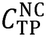 is determined by the gain from the papillary dermis, exchange with the systemic plasma by blood perfusion, and local drug release, as

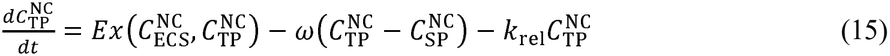

Where ω is the blood perfusion rate in the papillary dermis. 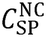 is the nanocarrier concentration in the systemic plasma.

The free concentration in the tissue plasma is subject to the drug gain from the papillary dermis, exchange with the systemic plasma, and local drug release, as

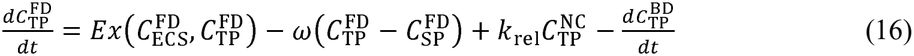

where 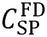 is the free drug concentration in the systemic plasma. 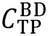 is the bound drug concentration in the tissue plasma. **Equation (16)** can be simplified as

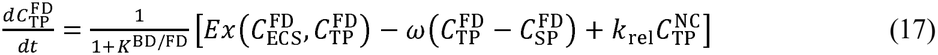

The nanocarrier concentration in the systemic plasma 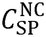 depends on the exchange with the tissue plasma, local drug release, and plasma clearance, as

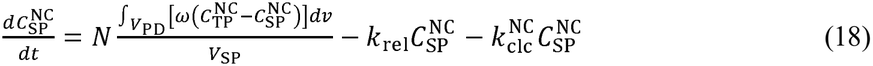

where *N* is the number of microneedles on a backing patch. *V*_SP_ is the volume of the systemic plasma. 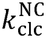 is the plasma clearance of nanocarriers.

The systemic concentration of the free drug 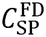 is subject to the exchange with the systemic plasma, drug release, and plasma clearance, as

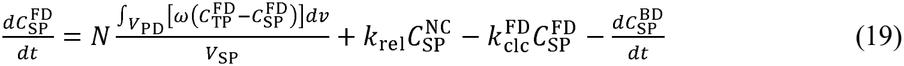

where 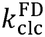 is the plasma clearance of the free drug. 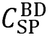 is the bound drug concentration in the systemic plasma. **Equation (19)** can be further simplified as

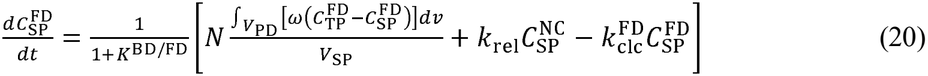

#### 2.1.3. Heat transfer model

The patch backing is assumed to be removed following microneedle insertion, leaving the dissolving microneedles embedded within the skin. Consequently, the thermal resistance and water-vapour permeability of the backing are not included in the model. The tissue temperature *T*_tis_ is governed by Pennes’ bioheat transfer model, determined by heat conduction, heat exchange with tissue plasma, and heat generated due to metabolism [28], as

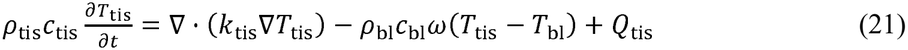

where ρ_tis_ and ρ_bl_ are the density of skin tissue and blood, respectively. *c*_tis_ is the specific heat of the skin tissue, and *c*_bl_ is that for the blood. *Q*_tis_ is heat generation rate due to metabolism. *T*_bl_ is the blood temperature, maintained at 37°*C. k*_tis_ is the tissue thermal conductivity.

The temperature of the microneedle (*T*_MN_) is governed by conduction, as

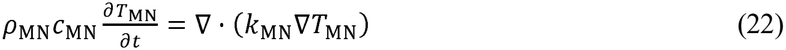

in which ρ_MN_ is the density of the microneedle, and *c*_MN_ is its specific heat. *k*_MN_ is the microneedle thermal conductivity.

#### 2.2. Model geometry

Given that multiple microneedles are commonly mounted with equal centre-to-centre distance on a backing patch, a representative volume element can be selected, as shown in **Figure 2(a)** and (b). In this study, the array consists of 10 by 10 pagoda-shaped microneedles [29] spaced 600μm apart. A 2D axisymmetric modelling configuration is adopted, with the real dimensions of the skin layers [30], as shown in **Figure 2(c)**. The base diameter of the microneedle is 150μm. The height is 450μm, which is sufficient to penetrate the top layers to reach the papillary dermis, where the blood and lymphatic capillaries are located. The computational domain is discretised with about 70,000 triangular elements, which is obtained after a mesh sensitivity study. The finest elements with a size of 0.002μm implemented at the microneedle-tissue interface to obtain high-resolution solutions.

**Figure 2.**
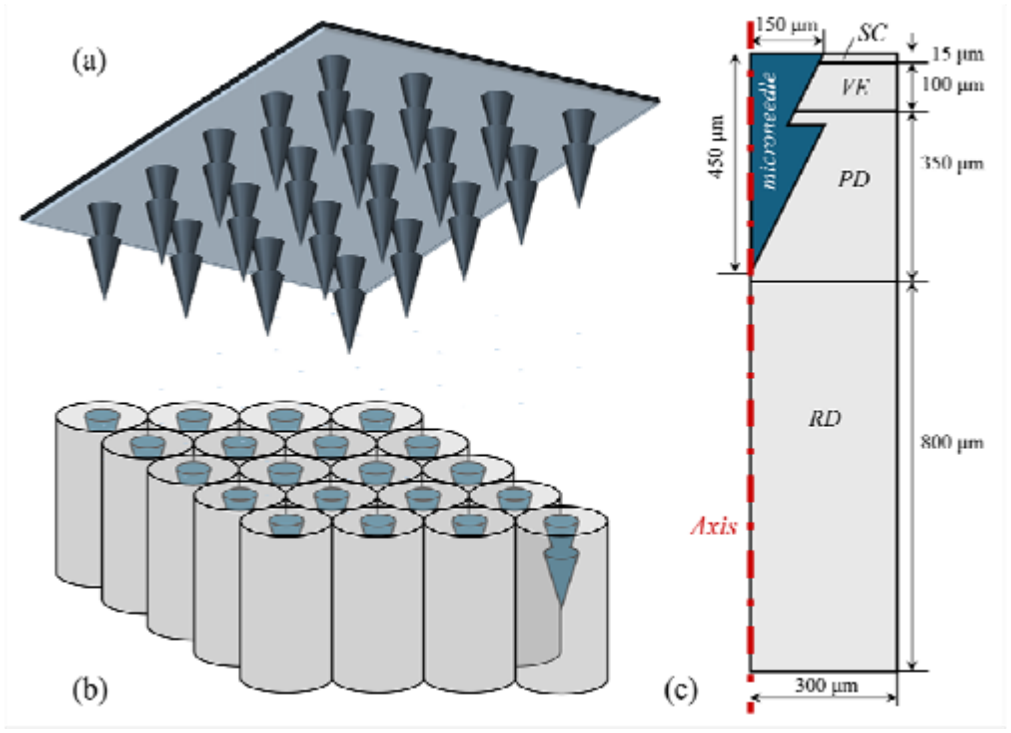
Model geometry. (a) The microneedle array on the backing patch. (b) The array of representative volume elements when microneedles are implemented into the skin. (c) Modelling configuration. The thickness of each skin layer is extracted from the Ref. [30].

### 2.3. Model parameters

The tissue-related and drug-related properties are summarised in **Table 1** and **Table 2**, respectively. Doxorubicin is adopted as the representative drug. The volume fractions of extracellular and intracellular space is 0.2 and 0.65, respectively [26]. The volume of systemic plasma is 3.0 L, accounting for 60% [31] of the total volume of the blood [32]. Owing to their high water content, the thermophysical properties of hydrated microneedles are assumed to be close to those of water, with a density of, specific heat capacity of, and thermal conductivity of [33]. It is worth noting that the rate at which microneedles deposit nanocarriers is not always identical to their dissolution rate. Microneedles typically begin depositing nanocarriers shortly after rapid hydration, whereas complete dissolution generally occurs over a longer timescale. The literature indicates that full microneedle hydration typically occurs on the order of minutes [34,35]; therefore, the deposition rate is taken as. The partition coefficient of the nanocarrier between the cell membrane and extracellular space varies depending on the nanocarrier formulation, measured in the range from 0.07 to 27.78 [36,37]. Therefore, the average value of 13.86 is applied. The temperature sensitivities of key parameters are illustrated below.

**Table 1.** Tissue-related model parameters at 37°C.

| Symbol | Parameter (unit) | in stratum corneum | in viable epidermis | in papillary dermis | in reticular dermis |
|---|---|---|---|---|---|
|  | Tissue density ( ) | [38] | [38] | [38] | [38] |
|  | Tissue permeability ( ) |  | [39] | [39] | [39] |
|  | Specific heat ( ) | [38] | [38] | [38] | [38] |
|  | Thermal conductivity ( ) | [38] | [38] | [38] | [38] |
|  | Metabolic heat generation ( ) | [38] | [38] | [38] | [38] |
|  | Interstitial fluid density ( ) |  | [40] | [40] | [40] |
| *μ*<sub>isf</sub> | Interstitial fluid viscosity (Pa · s) | − | 7.8 × 10<sup>−4</sup> [41] | 7.8 × 10<sup>−4</sup> [41] | 7.8 × 10<sup>−4</sup> [41] |
| *p*<sub>bl</sub> | Blood pressure (Pa) | − | − | 2080 [40] | − |
| *p*<sub>ly</sub> | Lymphatic pressure (Pa) | − | − | 0 | − |
| *σ*<sub>bp</sub> | Reflection coefficient of blood protein (1) | − | − | 0.91 [40] | − |
| Δ*π*<sub>b,i</sub> | Osmotic pressure difference across capillary wall (Pa) | − | − | 1340 [40] | − |
| *L*<sub>bv</sub> | Hydraulic conductivity of capillary wall (m/Pa/s) | − | − | 2.7 × 10<sup>−12</sup>[40] | − |
| *S*<sub>bv</sub>/*V*<sub>tis</sub> | Surface area of capillary wall per unit tissue volume (1/m) | − | − | 6000 [42] | − |
| *L*<sub>lv</sub> *S*<sub>lv</sub>/*V*<sub>tis</sub> | Fluid loss rate to the lymphatic vessel (1/Pa/s) | − | − | 4.2 × 10<sup>−7</sup> [40] | − |

**Table 2.**
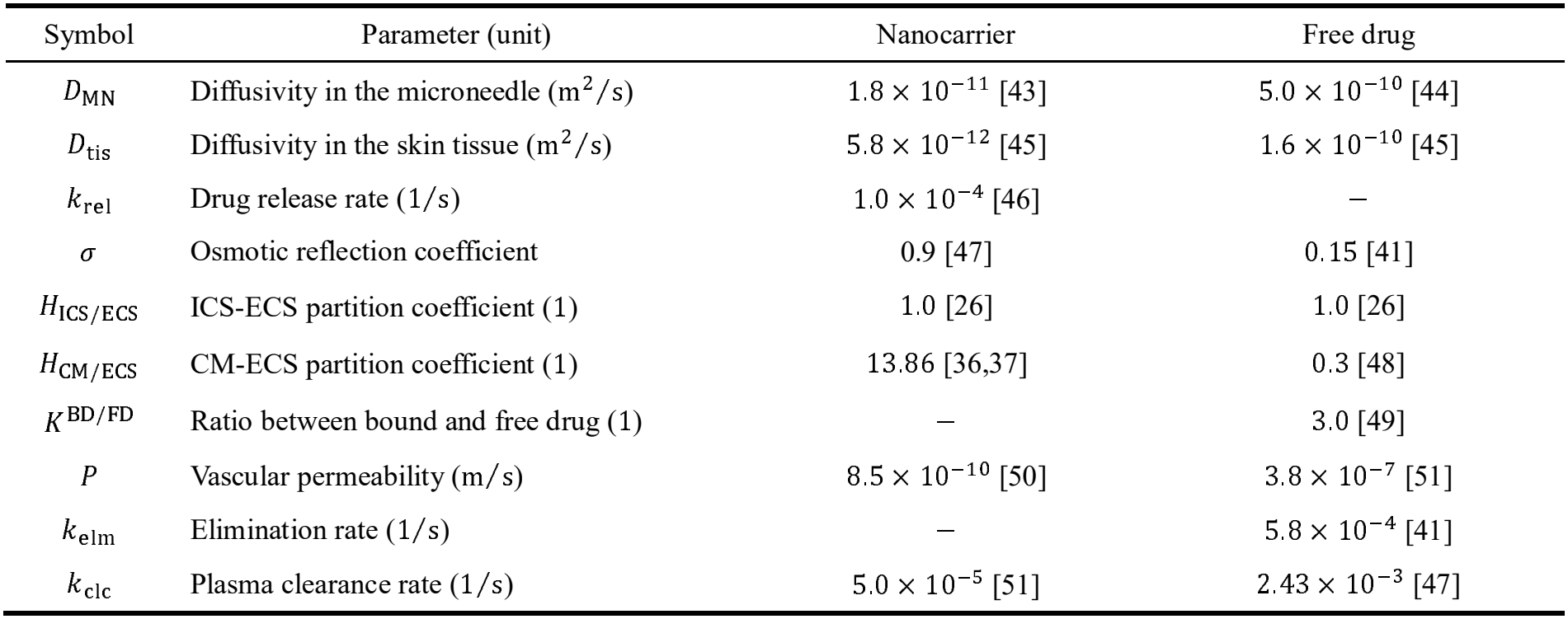
Drug-related model parameters at 37°C.

| Symbol | Parameter (unit) | Nanocarrier | Free drug |
|---|---|---|---|
| *D*<sub>MN</sub> | Diffusivity in the microneedle (m<sup>2</sup>/s) | 1.8 × 10<sup>−11</sup> [43] | 5.0 × 10<sup>−10</sup> [44] |
| *D*<sub>tis</sub> | Diffusivity in the skin tissue (m<sup>2</sup>/s) | 5.8 × 10<sup>−12</sup> [45] | 1.6 × 10<sup>−10</sup> [45] |
| *k*<sub>rel</sub> | Drug release rate (1/s) | 1.0 × 10<sup>−4</sup> [46] | − |
| *σ* | Osmotic reflection coefficient | 0.9 [47] | 0.15 [41] |
| *H*<sub>ICS/ECS</sub> | ICS-ECS partition coefficient (1) | 1.0 [26] | 1.0 [26] |
| *H*<sub>CM/ECS</sub> | CM-ECS partition coefficient (1) | 13.86 [36,37] | 0.3 [48] |
| *K*<sup>BD/FD</sup> | Ratio between bound and free drug (1) | − | 3.0 [49] |
| *P* | Vascular permeability (m/s) | 8.5 × 10<sup>−10</sup> [50] | 3.8 × 10<sup>−7</sup> [51] |
| *k*<sub>elm</sub> | Elimination rate (1/s) | − | 5.8 × 10<sup>−4</sup> [41] |
| *k*<sub>clc</sub> | Plasma clearance rate (1/s) | 5.0 × 10<sup>−5</sup> [51] | 2.43 × 10<sup>−3</sup> [47] |

#### 3.2.1 Blood perfusion rate

Blood perfusion rate stands for the velocity of blood flow through the papillary dermis. It shows significant temperature dependence, particularly as the reduction in this rate is clearly present at 30 °C to 33°C and reaches the maximum at approximately 15°C [52]. However, there is a lack of a comprehensive quantitative relationship to describe the reaction of the blood perfusion rate to the change in temperature. This is largely due to the remarkable variation subject to the location of the body, the age-related variation, and inter-individual differences. A log-sigmoidal relationship was developed based on the reported blood perfusion rates at different temperatures [52], as

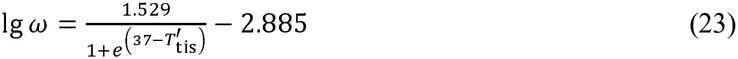

where 37 °C is the reference temperature.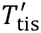is the tissue temperature in degrees Celsius, as 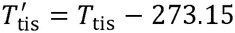.

#### 2.3.2. Transepidermal water loss

Transepidermal water loss (TEWL) describes the water transfer from the skin tissues to the atmosphere, occurring at the skin surface, i.e. the stratum corneum. The TEWL rate strongly depends on the environmental factors, including the temperature, air velocity, and relative humidity. An empirical relationship was developed to define TEWL velocity as a function of air velocity and relative humidity [23,53], while another empirical relationship was developed to correlate the mass flow of TEWL (in the unit mg⁄m^2^⁄hr) with the temperature at the skin surface, *T*_tis,sur_, [54], as

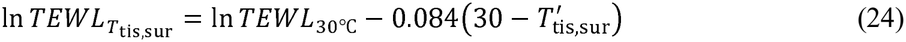

where the rate at 30 °C (*TEWL*_30°C_) serves as the reference, which is calculated [23,53] under the condition of 0.1m⁄s air velocity and 50% relative humidity.

#### 2.3.3. Dynamic viscosity

Since dynamic viscosity is an intrinsic fluid property that characterises resistance to deformation under an applied shear rate and is strongly dependent on environmental temperature, its variation with temperature must be considered. As interstitial fluid consists predominantly of water, it is assumed to exhibit the same temperature-dependent viscosity behaviour as water. Hence, the dynamic viscosity of interstitial fluid at a given tissue temperature, 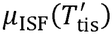, is estimated by scaling its value at normal body temperature (*μ*_ISF,37°C_) using a temperature-dependent correction factor 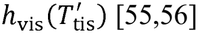, as

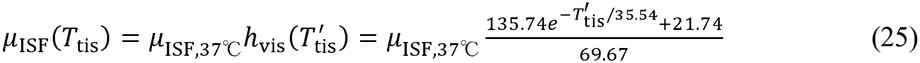

#### 2.3.4. Vascular permeability

Vascular permeability reflects the ability of therapeutic agents to cross the blood capillary wall. It was measured 4.46, 8.07 and 11.63 times higher at the temperatures 40 °C, 41 °C, and 42 °C as compared to the value at 39 °C, while the value remained relatively constant when the temperature was below 39 °C [57]. Therefore, its thermal sensitivity can be expressed as a function of temperature [57] through curve fitting, as

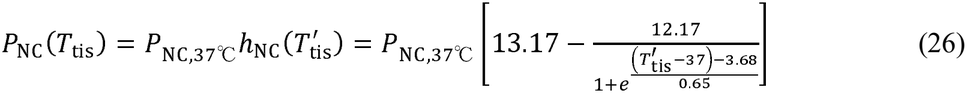

The logarithmic permeability of doxorubicin was reported to vary linearly with temperature, which can be described by the following empirical relationship [55], as

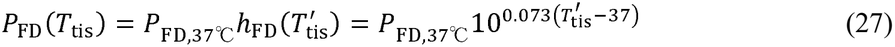

#### 2.3.5. Diffusion coefficient

Diffusivity is a measure of the mobility of a drug within biological tissue arising from thermal fluctuations. Following the Einstein-Stokes relation, the diffusivities of both nanocarriers and small-molecule drugs *D*(*T*_tis_) can be determined from the local temperature and interstitial fluid viscosity [55] as

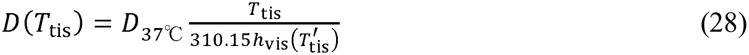

Where *D*_37°C_ is the diffusivity at normal body temperature.

#### 2.3.6. Metabolic heat product

The metabolic heat product is correlated to the tissue temperature [58], as

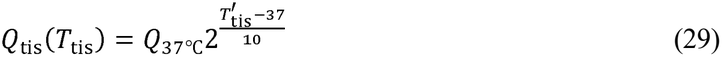

Where *Q*_37 °C_ is the reference metabolic heat product at normal body temperature 37 °C.

### 2.4. Boundary conditions

Since the TEWL occurs at the skin surface through evaporation, the water flux from viable epidermis to the stratum corneum is the same as the TEWL, following the principle of mass conservation. Therefore, the TEWL rate is imposed at the interface between the viable epidermis and stratum corneum, which is impermeable to drugs. The drug flux at the microneedle-tissue interface is governed by

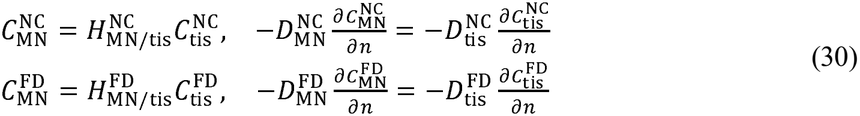

where 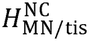 and 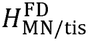 are the partition coefficients of the nanocarrier and free drug between the microneedle and the surrounding skin tissue, respectively. They are set to be 1.0 since both phases are aqueous. The microneedle surface is assumed to be rigid with no slip. The ambient temperature is imposed at the surface of the stratum corneum and the bottom of the microneedle, which are exposed to the surrounding environment. All variables are continuous at the interfaces between each two viable skin tissues, while the systemic boundary condition is applied at the lateral side of the representative volume element. The continuous boundary condition is also imposed at the microneedle-tissue interface for heat transfer. No flux of interstitial fluid and drug is imposed at the bottom side, where the temperature is assumed to remain at 37 °C.

### 2.5. Numerical method

The mathematical model is solved in COMSOL Multiphysics using the finite element method to generate numerical solutions, subject to the model parameters and boundary conditions. Although the microneedles are commonly stored at 4-8 °C, they are usually placed at room temperature for several minutes prior to drug administration, enabling their temperature to reach the ambient temperature. Hence, the initial microneedle temperature is set to be the same as the ambient temperature, while all drugs are assumed to be well encapsulated in the nanocarriers, which are uniformly loaded in the microneedles before treatment starts. The fluid flow model and heat transfer model are solved under the initial conditions first at steady state to generate the hydraulic and thermal environment. The obtained velocity, pressure and temperature are then imported into the full mathematical model to simulate the delivery processes in a transient manner. The time step is set to be 0.1 s, obtained after a time step sensitivity study. The conservation criteria are set to be 1×10^−5^.

### 2.6. Pharmacokinetic indices

The pharmacokinetic (PK) parameters summarised in **Table 3** are applied to evaluate the effect of ambient temperature on transdermal drug delivery in each skin layer and in the blood compartments, based on the spatially averaged concentration within each compartment, 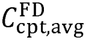, defined as follows:

**Table 3.**
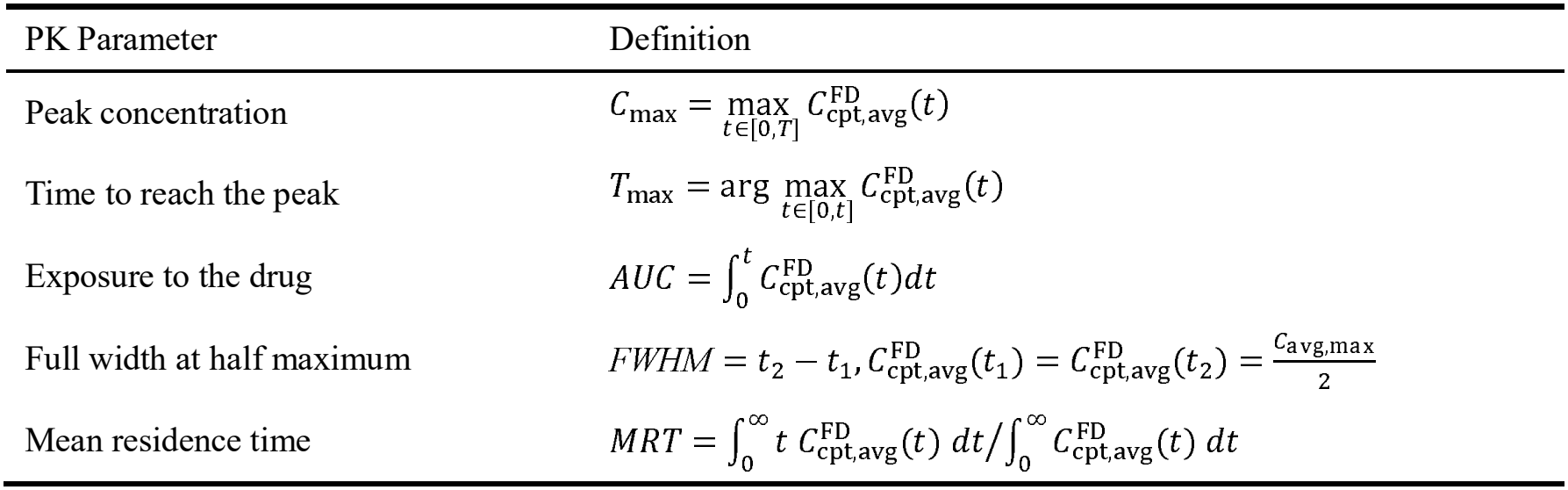
PK parameters for assessing the delivery outcomes.

| PK Parameter | Definition |
|---|---|
| Peak concentration | $C_{\max} = \max_{t \in [0,T]} C_{\text{cpt,avg}}^{\text{FD}}(t)$ |
| Time to reach the peak | $T_{\max} = \arg \max_{t \in [0,t]} C_{\text{cpt,avg}}^{\text{FD}}(t)$ |
| Exposure to the drug | $AUC = \int_0^t C_{\text{cpt,avg}}^{\text{FD}}(t) dt$ |
| Full width at half maximum | $FWHM = t_2 - t_1, C_{\text{cpt,avg}}^{\text{FD}}(t_1) = C_{\text{cpt,avg}}^{\text{FD}}(t_2) = \frac{C_{\text{avg,max}}}{2}$ |
| Mean residence time | $MRT = \int_0^\infty t \, C_{\text{cpt,avg}}^{\text{FD}}(t) \, dt / \int_0^\infty C_{\text{cpt,avg}}^{\text{FD}}(t) \, dt$ |

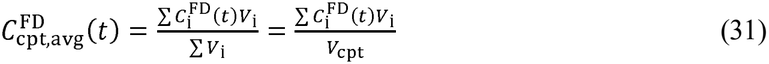

where 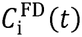 is the local drug concentration in the studied compartment. *V*_*i*_ is the local volume of the compartment, and *V*_cpt_ is its total volume.

## 3. Results

In skin tissue, drug transport occurs within the extracellular space saturated with interstitial fluid flow. Both fluid flow and drug transport are modulated by ambient temperature, subject to the thermal sensitivity of tissue properties and drug transport parameters. To characterise this physical microenvironment under varying thermal conditions, the coupled heat transfer and fluid transport models are solved. The results indicate that both heat transfer and fluid flow reach quasi-steady states within seconds. This rapid equilibration arises from the comparable thermal and transport properties of the hydrated microneedle and surrounding skin tissue, as well as the low dimension of the skin layers, as shown in **Figure 2**. Given that this equilibration timescale is orders of magnitude shorter than the hours-long drug delivery process, subsequent analyses focus on the steady-state temperature and interstitial fluid fields, as shown in **Figure 3**. A continuous temperature gradient is observed throughout the skin, ranging from the stratum corneum at the skin surface to the deep reticular dermis, with its magnitude increasing with the temperature difference between ambient conditions and physiological body temperature. Notably, at equivalent depths, temperature distributions within the microneedle and native skin tissue are nearly identical, due to their similar thermal properties. The interstitial fluid pressure exhibits a pronounced minimum at the upper boundary of the viable epidermis, primarily driven by the TEWL. A significant pressure gradient is confined to the viable epidermis and papillary dermis, whereas the deep reticular dermis exhibits a uniform pressure field. This spatial heterogeneity reflects the vascular architecture, with capillary networks predominantly distributed within the papillary dermis, where exchange between blood, lymphatic, and interstitial compartments drives local pressure equilibration. Importantly, tissue pressure increases with ambient temperature, mediated by the temperature dependence of TEWL. Consequently, elevated ambient temperatures enhance interstitial fluid flow intensity. However, the simulations reveal that temperature variations primarily affect the magnitude of flow velocity, while the spatial structure and flow direction remain invariant. Specifically, interstitial fluid flow is largely confined to the upper papillary dermis and viable epidermis, directed outward towards the skin surface; the peak velocities occur near the upper boundary of the viable epidermis.

**Figure 3.**
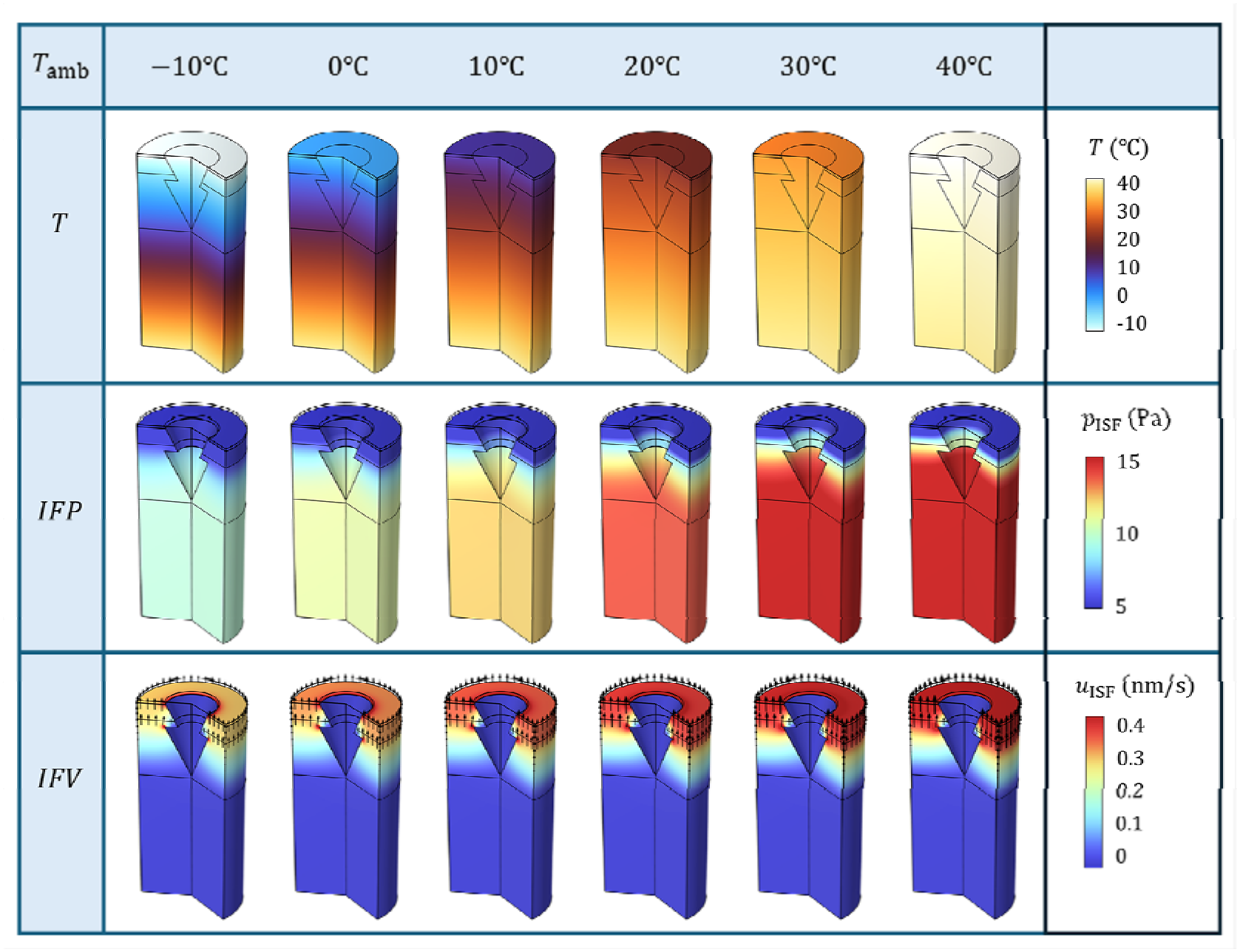
The impact of ambient temperature on the temperature field and interstitial fluid flow in the skin. The upper panel displays the temperature () of the skin tissues and microneedle. The middle and lower panels show the interstitial fluid pressure () and velocity (), respectively. The black arrows denote the flow direction.

Figure 4 illustrates the spatiotemporal distribution of drug concentration within the microneedle and surrounding skin tissue at selected time points under a reference ambient temperature of 20 °C. The results demonstrate that nanocarriers can be effectively delivered from the microneedle into the adjacent skin tissue, with penetration depth increasing during the first six hours. A marked decrease in nanocarrier concentration within the microneedle is observed after approximately six hours, although concentrations remain substantially higher than those in the surrounding tissue, confirming successful deposition into the skin. Thereafter, nanocarrier levels progressively decline and become negligible after approximately 36 hours. In contrast, free drug exhibits a distinct transport behaviour. At one hour post-administration, its concentration is slightly lower within the microneedle than in the surrounding skin tissue, since drug release occurs in the tissue, followed by diffusion-driven back-transport into the microneedle. This suggests that the microneedle system can act as a transient drug reservoir, enabling sustained release. Over the first six hours, free drug concentration increases in both the microneedle and skin tissue, with peak levels observed in the viable epidermis and upper papillary dermis, regions directly adjacent to the microneedle interface. Subsequently, concentrations decrease significantly after 12 hours and continue to decline gradually, reaching negligible levels by 72 hours. The drug distribution presents similar behaviours under other ambient temperatures; the results are not presented explicitly due to the limit in space.

**Figure 4.**
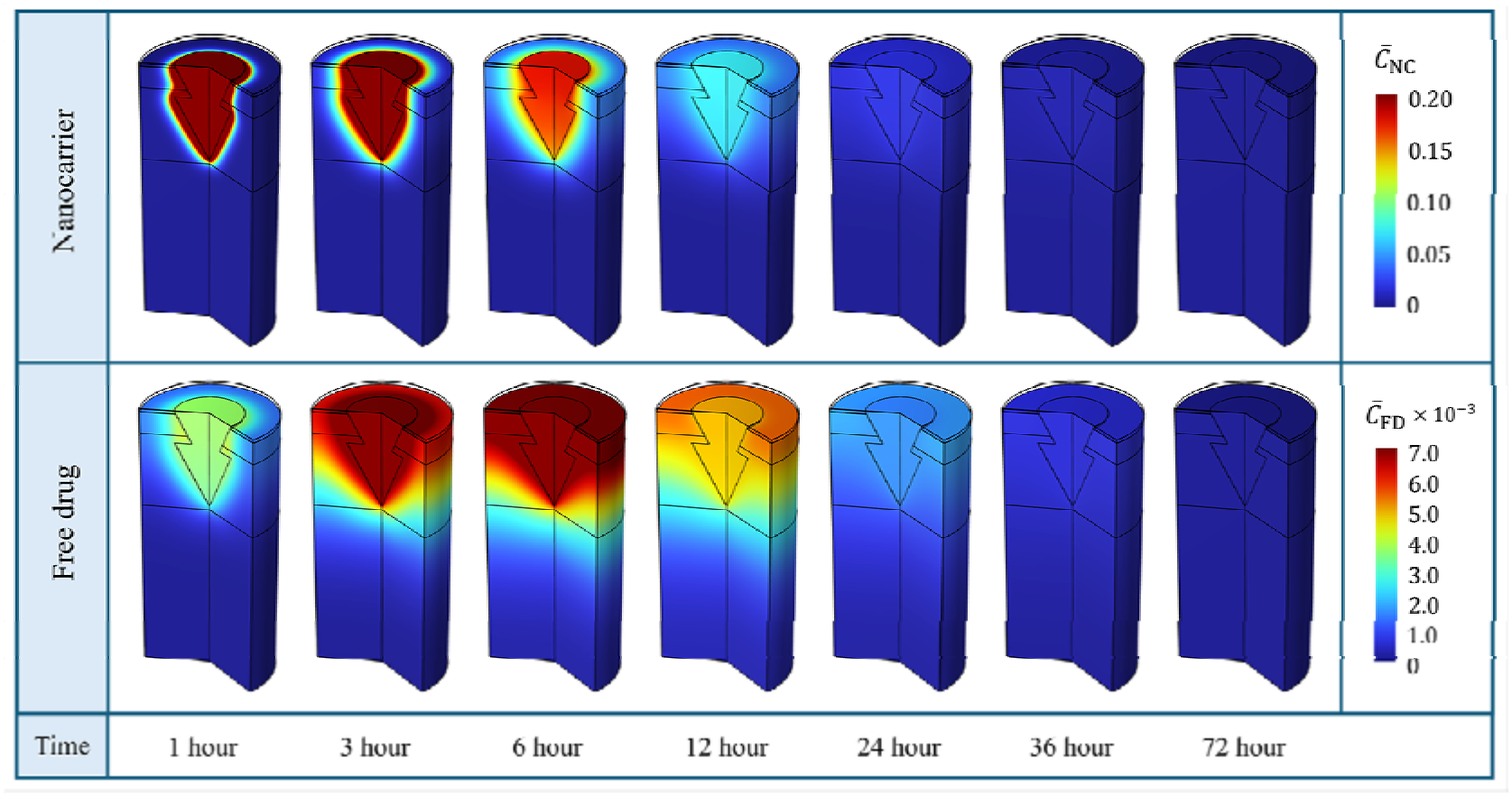
Distribution of nanocarriers and free drug in the microneedle and skin tissues at different time points at the reference ambient temperature of 20 □. The concentration is normalised by the initial concentration of the drug loaded in the microneedle.

Figure 5 presents the temporal evolution of the volume-averaged concentration of deposited nanocarriers in different compartments. As shown in **Figure 5(a)**, nanocarrier concentration in the microneedle presents an initial burst increase due to deposition, followed by a gradual decline as nanocarriers diffuse into the surrounding skin tissue. Increasing ambient temperature reduces the peak concentration and accelerates the subsequent decay. This behaviour is primarily attributed to the temperature-dependent increase in nanocarrier diffusivity, which enhances transport away from the microneedle and promotes redistribution into adjacent tissue regions. Consequently, nanocarrier concentrations in the viable epidermis and papillary dermis exhibit faster temporal dynamics at elevated temperatures, characterised by higher peak concentrations followed by more rapid depletion after the peak is reached, see **Figure 5(b) and (c)**. In contrast, since the reticular dermis represents the downstream region of the transport pathway and primarily acts as a receiving compartment for nanocarrier accumulation, nanocarrier concentration in this layer remains positively correlated with ambient temperature throughout the delivery period, as displayed in **Figure 5(d)**. Distinct transport behaviour is also observed within the blood compartments. The nanocarrier concentration in tissue plasma exhibits trends similar to those in the papillary dermis when ambient temperature ranges from −10 °C to 30 °C, see **Figure 5(e)**. This response is driven by enhanced concentration gradients across the vascular wall. However, at 40 °C, tissue plasma concentration decreases markedly. This transition arises from substantially elevated blood perfusion, which dominates over other mechanisms in this compartment, such as the increased vascular permeability, and rapidly transfers nanocarriers into the systemic circulation. Consequently, substantially higher nanocarrier concentrations are observed in the systemic plasma, as shown in **Figure 5(f)**.

**Figure 5.**
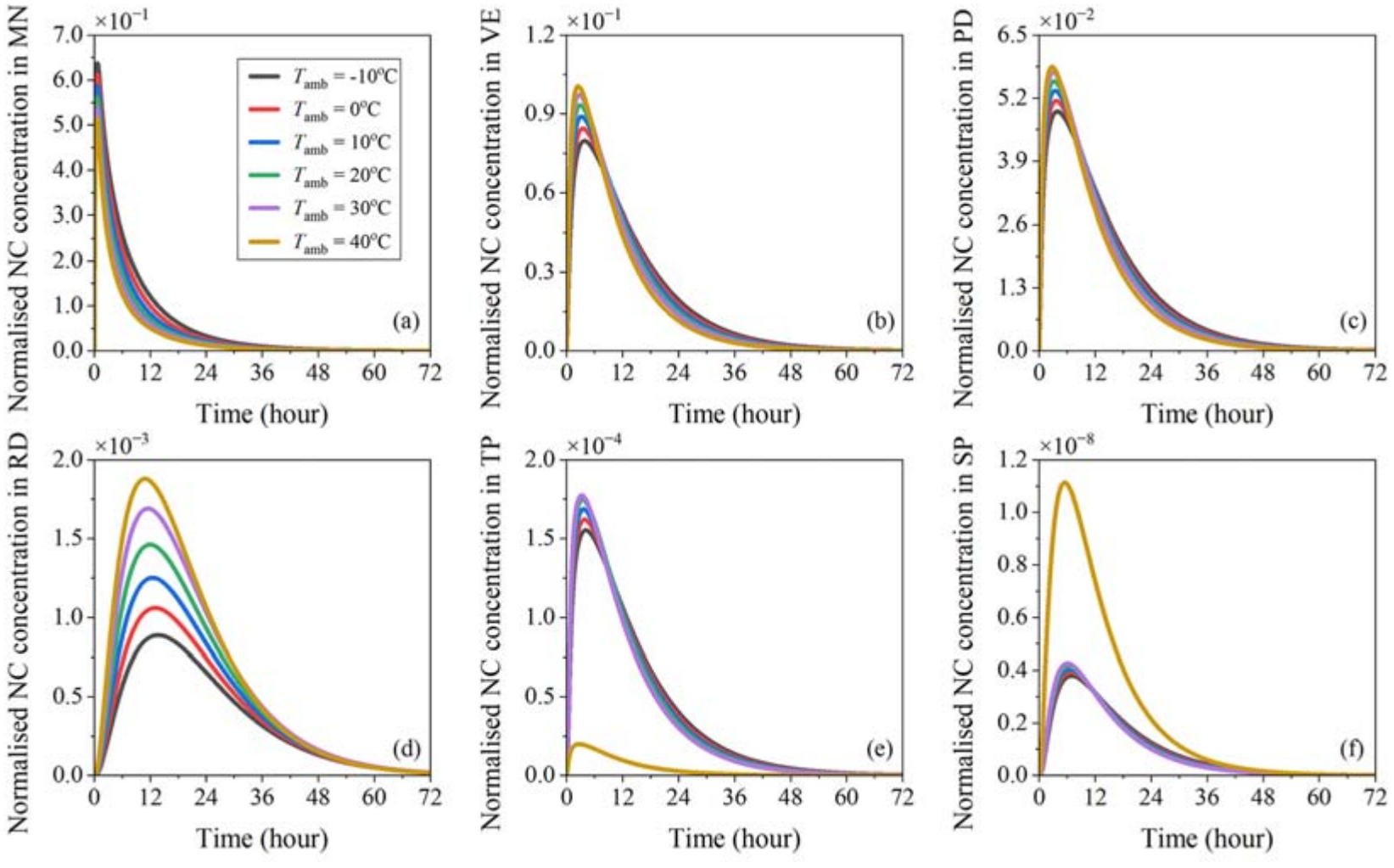
Time courses of volume-averaged deposited nanocarrier concentration. Nanocarriers in the (a) microneedle, MN, (b) viable epidermis, VE, (c) papillary dermis, PD, (d) reticular dermis, RD, (e) tissue plasma, TP, and (f) systemic plasma, SP. The abbreviation definitions are applied to the following figures.

Figure 6 compares the relative contributions of different transport mechanisms governing nanocarrier concentration in each compartment, together with their temporal evolution under different ambient temperatures. For each compartment, the summed relative importance of all mechanisms at a given time point and temperature is normalised to unity.

**Figure 6.**
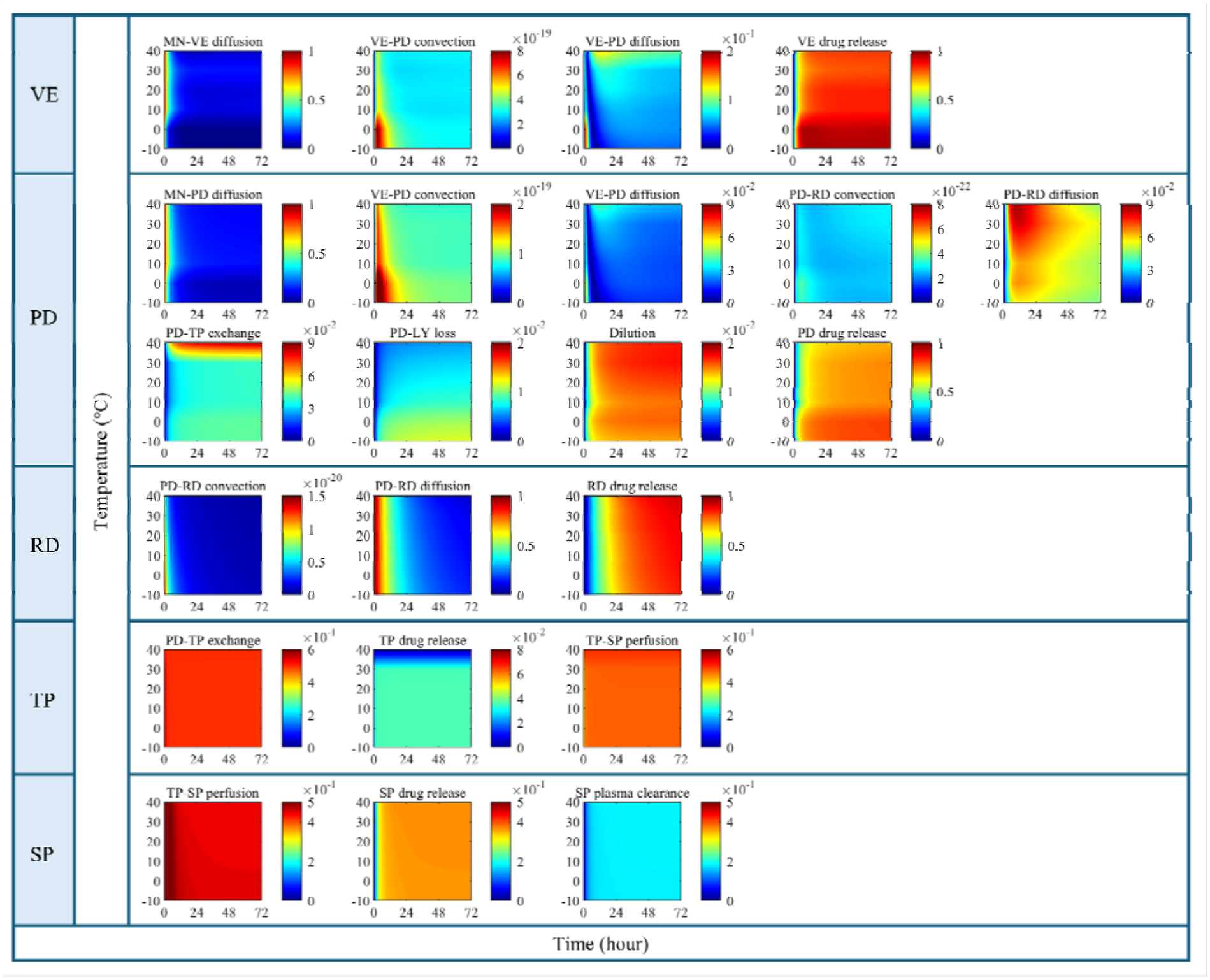
Relative importances of sources and sinks of nanocarrier concentration as a function of ambient temperature and time.

Within the viable epidermis, nanocarrier diffusion from the microneedle into the surrounding tissue dominates only during the early stage of administration, after which its relative contribution declines rapidly with time. This process represents the nanocarrier supply from the microneedle into the skin and decreases progressively as nanocarrier content within the microneedle is depleted, consistent with the trends shown in **Figure 5(a)**. In contrast, drug release plays a comparatively minor role during the initial delivery stage but subsequently becomes the dominant determinant of nanocarrier concentration within this layer. Moreover, its relative importance decreases with ambient temperature. The simulations further demonstrate that nanocarrier transport from the papillary dermis into the viable epidermis via diffusion and convection contributes less substantially to local concentration dynamics. However, the relative importance of diffusion increases moderately at elevated ambient temperatures due to enhanced diffusivity. Consequently, the relative contribution of convection and drug release decreases under high-temperature conditions.

Within the papillary dermis, nanocarrier diffusion from the microneedle into the tissue and drug release remain the dominant mechanisms during the early and intermediate-to-late stages of administration, respectively. Compared with transport between the papillary dermis and viable epidermis, diffusion exchange with the reticular dermis plays a more important role. This behaviour arises from the larger concentration gradients between the papillary and reticular dermis, as illustrated in **Figure 4**, which promote stronger diffusive transport. In contrast, convective exchange with the reticular dermis is weaker than that with the viable epidermis. This is primarily because interstitial fluid flow is concentrated within the viable epidermis and upper papillary dermis, whereas flow within the reticular dermis is substantially weaker, as shown in **Figure 3**. Exchange with tissue plasma also influences nanocarrier concentration within the papillary dermis, particularly when ambient temperature approaches 40 °C. This enhancement is driven by increased vascular permeability together with larger transvascular concentration gradients at this temperature, consistent with the results presented in **Figure 5**. Notably, fluid exchange among the blood circulation, skin tissue, and lymphatic system also dilutes nanocarrier concentration to some extent, with this dilution effect exerting a greater influence than lymphatic drainage.

Nanocarriers within the reticular dermis are primarily supplied from the papillary dermis. The simulations indicate that diffusion-dominated transport governs nanocarrier accumulation in this layer during the early stage of administration, whereas convection remains several orders of magnitude weaker due to the relatively low interstitial fluid velocity in the reticular dermis. During the intermediate and late stages, nanocarrier concentration becomes predominantly determined by drug release kinetics.

In tissue plasma, nanocarrier concentration is governed primarily by exchange with the surrounding skin tissue, followed by blood perfusion. The relative importance of blood perfusion increases moderately with temperature owing to elevated perfusion rates under warmer conditions. Consequently, the relative contribution of drug release, which represents the last influential mechanism, decreases at higher temperatures. Within systemic plasma, blood perfusion overwhelmingly dominates nanocarrier concentration dynamics, followed by drug release and plasma clearance.

Figure 7 illustrates the temporal evolution of free-drug concentration within each compartment under different ambient temperatures. Similar temperature-dependent behaviours are observed in the microneedle, viable epidermis, and papillary dermis, as shown in **Figure 7 (a), (b) and (c)**. Specifically, increasing ambient temperature leads to lower free-drug concentrations together with a slower decay phase. This behaviour is primarily attributable to the temperature dependence of drug diffusivity. As shown in **Figure 3**, tissue and microneedle temperatures increase with ambient temperature, thereby enhancing diffusional transport and accelerating drug redistribution, despite the elevated nanocarrier concentrations observed in these compartments under warmer conditions (see **Figure 5**). In contrast, free-drug dynamics within the reticular dermis exhibit a more complex dependence on ambient temperature. Taking 10 °C as an approximate transition point, drug concentration initially increases with temperature before subsequently decreasing at higher temperatures. This non-monotonic response arises from the heterogeneous layered structure of the skin. Because blood capillaries are predominantly localised within the papillary dermis, a proportion of free drug entering from the upper tissue layers is transferred into tissue plasma before reaching the reticular dermis. Importantly, this transvascular transport process is strongly temperature dependent. As shown in **Figure 7(e)**, free-drug concentration within tissue plasma increases progressively as ambient temperature rises to 30 °C. This behaviour is primarily driven by increased vascular permeability, which enhances drug transport across vessel walls. However, at higher temperatures, although vascular permeability continues to increase, the enhancement in blood perfusion rate becomes substantially more pronounced. The resulting increase in blood perfusion promotes rapid drug transport into the systemic circulation, thereby reducing local drug concentration within tissue plasma. A similar temperature-dependent behaviour is also observed for the nanocarrier concentration in the tissue plasma, as shown in **Figure 5.**

Consequently, local drug release from nanocarriers further amplifies the observed thermal response of free-drug concentration. On the other hand, the enhanced blood perfusion under elevated temperatures produces a positive correlation between free-drug concentration and ambient temperature within systemic plasma. Therefore, the nonlinear temperature dependence of transvascular drug transport ultimately gives rise to the complex temperature-response behaviour observed in the reticular dermis.

**Figure 7.**
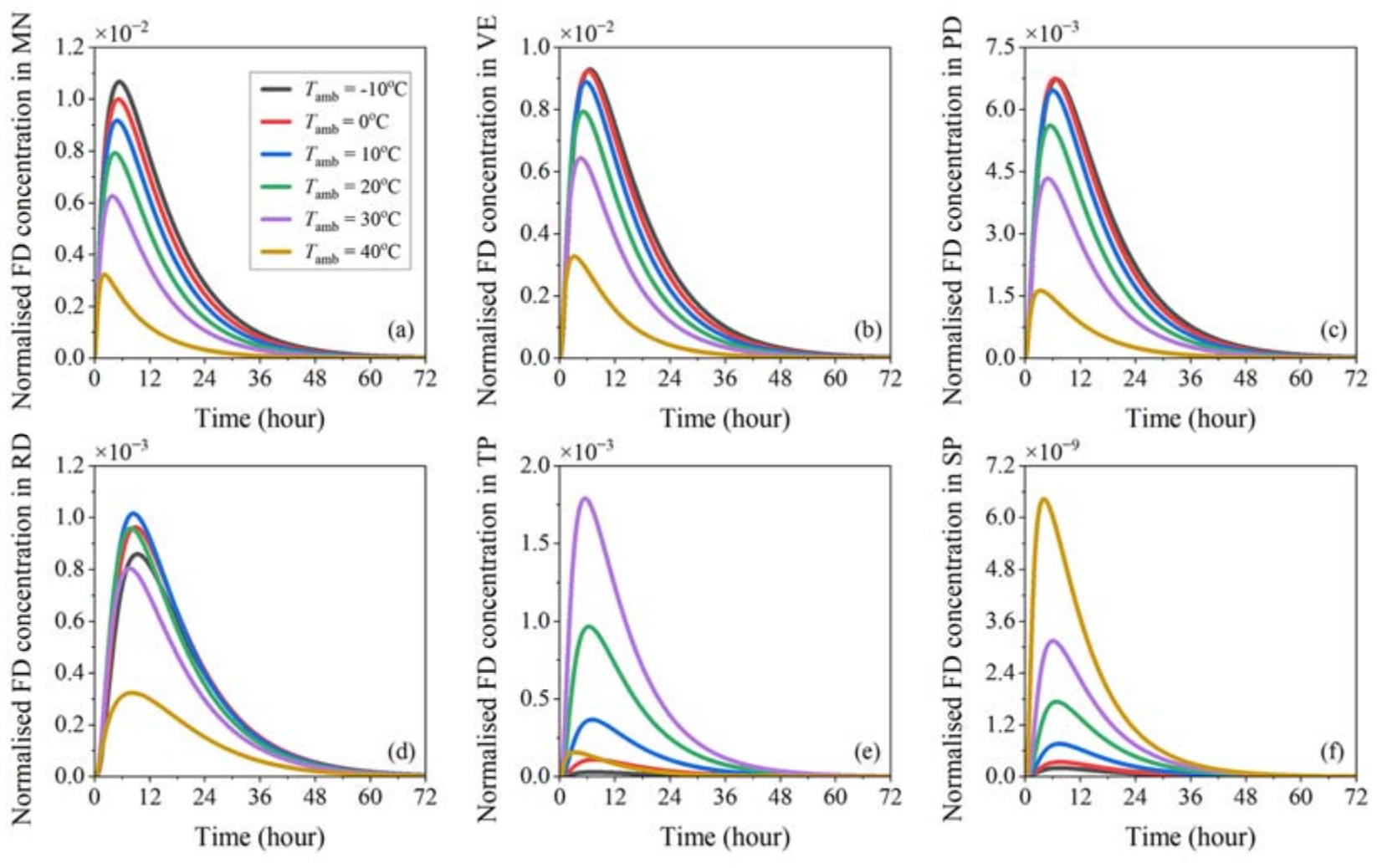
Time courses of volume-averaged free drug concentration. Free drug in the (a) microneedle, (b) viable epidermis, (c) papillary dermis, (d) reticular dermis, (e) tissue plasma, and (f) systemic plasma.

Figure 8 compares the relative importance of the different mechanisms governing free-drug concentration within each compartment, together with their temporal evolution under different ambient temperatures. For each compartment, the summed contribution of all mechanisms at a given time point and temperature is normalised to unity. Drug binding to proteins is not included in this analysis because it represents a reversible bidirectional process that does not directly alter overall drug availability within the system.

**Figure 8.**
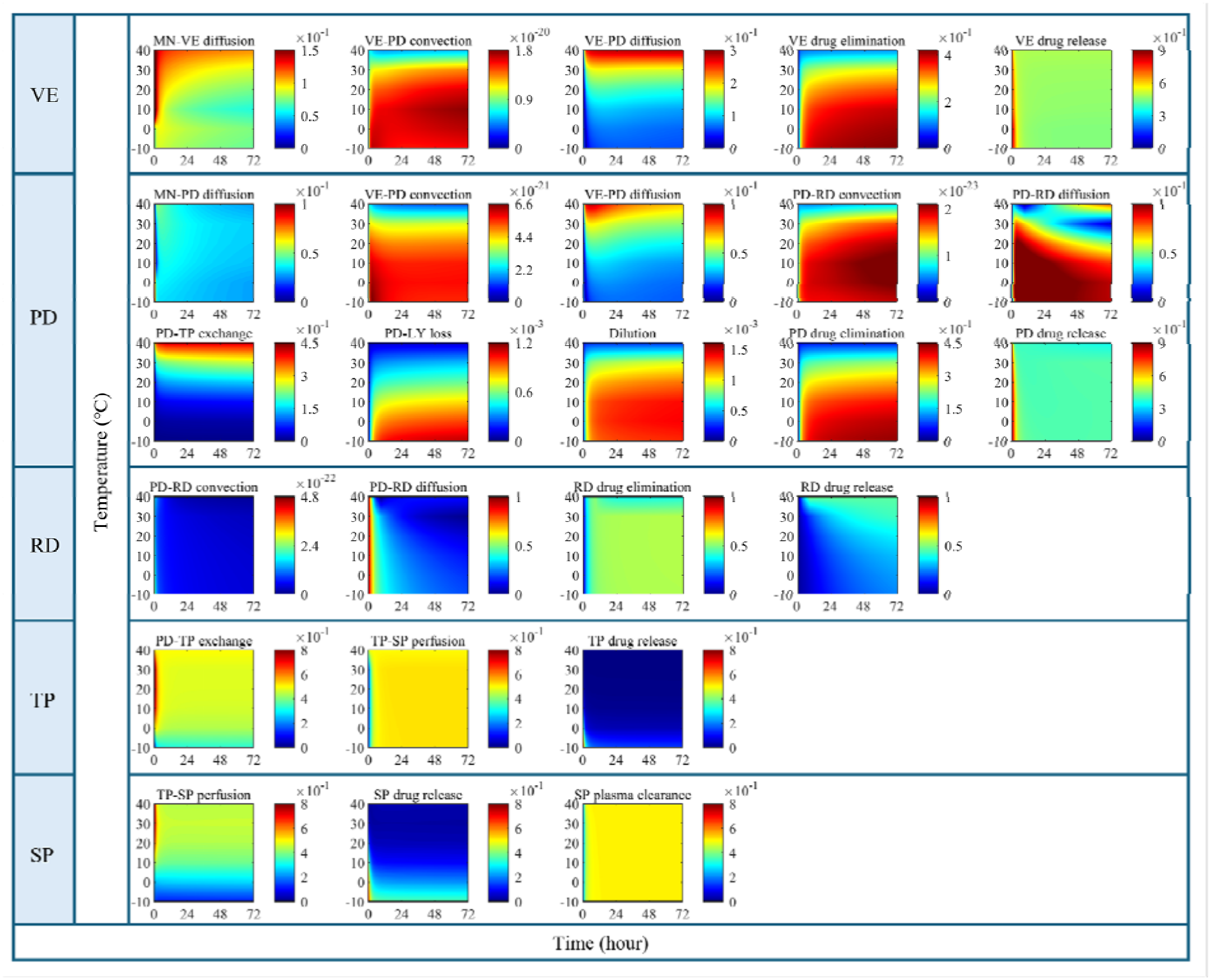
Relative importances of sources and sinks of free drug concentration as a function of ambient temperature and time.

Within the viable epidermis, all mechanisms contribute at broadly comparable magnitudes, except for convective transport from the papillary dermis, whose contribution is several orders of magnitude lower. Specifically, drug release from nanocarriers dominates during the early stage of administration. Although its relative contribution decreases over time, it remains at a comparatively stable level and accounts for nearly half of the total free-drug supply within this layer throughout most of the delivery process. Diffusive transport between the microneedle and the viable epidermis also plays an important role during the early stage of administration, with its relative contribution increasing at elevated temperatures owing to enhanced diffusivity. For the same reason, diffusion-mediated exchange between the viable epidermis and papillary dermis becomes increasingly important as ambient temperature rises. In contrast, drug elimination contributes more substantially under lower-temperature conditions.

Within the papillary dermis, drug release and drug elimination exhibit relative importance profiles broadly similar to those observed in the viable epidermis. Notably, the relative importance of diffusion between the papillary and reticular dermis decreases with increasing ambient temperature. This behaviour reflects the fact that diffusive flux depends not only on diffusivity but also on concentration gradients. Although free-drug diffusivity increases at higher temperatures, drug transport from the papillary dermis into tissue plasma reduces the concentration gradient between the two dermal layers. Importantly, the relative importance of this transvascular transport process increases progressively with temperature. In addition, dilution arising from fluid exchange between tissue compartments and loss to the lymphatic system represent the second important mechanisms within the papillary dermis. By contrast, convective exchange of free drug between skin layers contributes negligibly to local concentration dynamics.

Within the reticular dermis, convection remains relatively negligible. Diffusion-mediated transport from the papillary dermis dominates free-drug accumulation during the early stage of administration. However, its influence declines over time and is subsequently overtaken by drug elimination. Drug release from nanocarriers becomes increasingly important only during the late stage of delivery when the ambient temperature is high.

In tissue plasma, transvascular transport from the surrounding skin tissue dominates free-drug availability during the initial stage of administration. During the intermediate and late stages, however, free-drug concentration becomes primarily governed by blood perfusion. A similar behaviour is observed in systemic plasma, where blood perfusion dominates only during the early stage before being rapidly overtaken by plasma clearance, which remains the principal mechanism throughout the remainder of the delivery process. The results further demonstrate that drug release contributes comparatively little to free-drug concentration within the blood circulation.

Figure 9 compares the temperature-dependent variations of commonly used pharmacokinetic parameters across different compartments. **Figures 9(a) and (b)** present the peak drug concentration *(C*_*max*_) and the corresponding time required to reach the peak (*T*_*max*_), respectively. The results demonstrate that increasing ambient temperature causes drug concentration within the viable epidermis and papillary dermis to reach lower peak values over shorter timescales. In the reticular dermis, however, peak drug concentration initially increases with temperature before decreasing, reaching a maximum at approximately 10 °C. In contrast, the corresponding *T* _*max*_ exhibits a distinct temperature dependence. When ambient temperature remains below a temperature threshold, i.e. 30 □ in this study, the time required to reach peak concentration gradually decreases with increasing temperature. However, once the ambient temperature exceeds the temperature threshold, *T*_*max*_ begins to increase. Moreover, peak drug concentration within the blood compartments exhibits an approximately exponential increase with ambient temperature when the temperature remains below the temperature threshold of 30 □. A divergence emerges at the further elevated temperatures: within tissue plasma, *C*_*max*_ decreases rapidly due to the substantial increase in blood perfusion rate, whereas in systemic plasma, the peak concentration continues to increase exponentially. The simulations demonstrate that elevated ambient temperature accelerates the attainment of peak concentration in both blood compartments. **Figure 9(c)** compares the durations over which the peak drug concentrations are sustained. Increasing ambient temperature shortens the persistence of peak concentration within the viable epidermis, papillary dermis, and blood circulation. In contrast, within the reticular dermis, the peak duration decreases with increasing temperature below 30 □, but increases once ambient temperature exceeds the temperature threshold.

**Figure 9.**
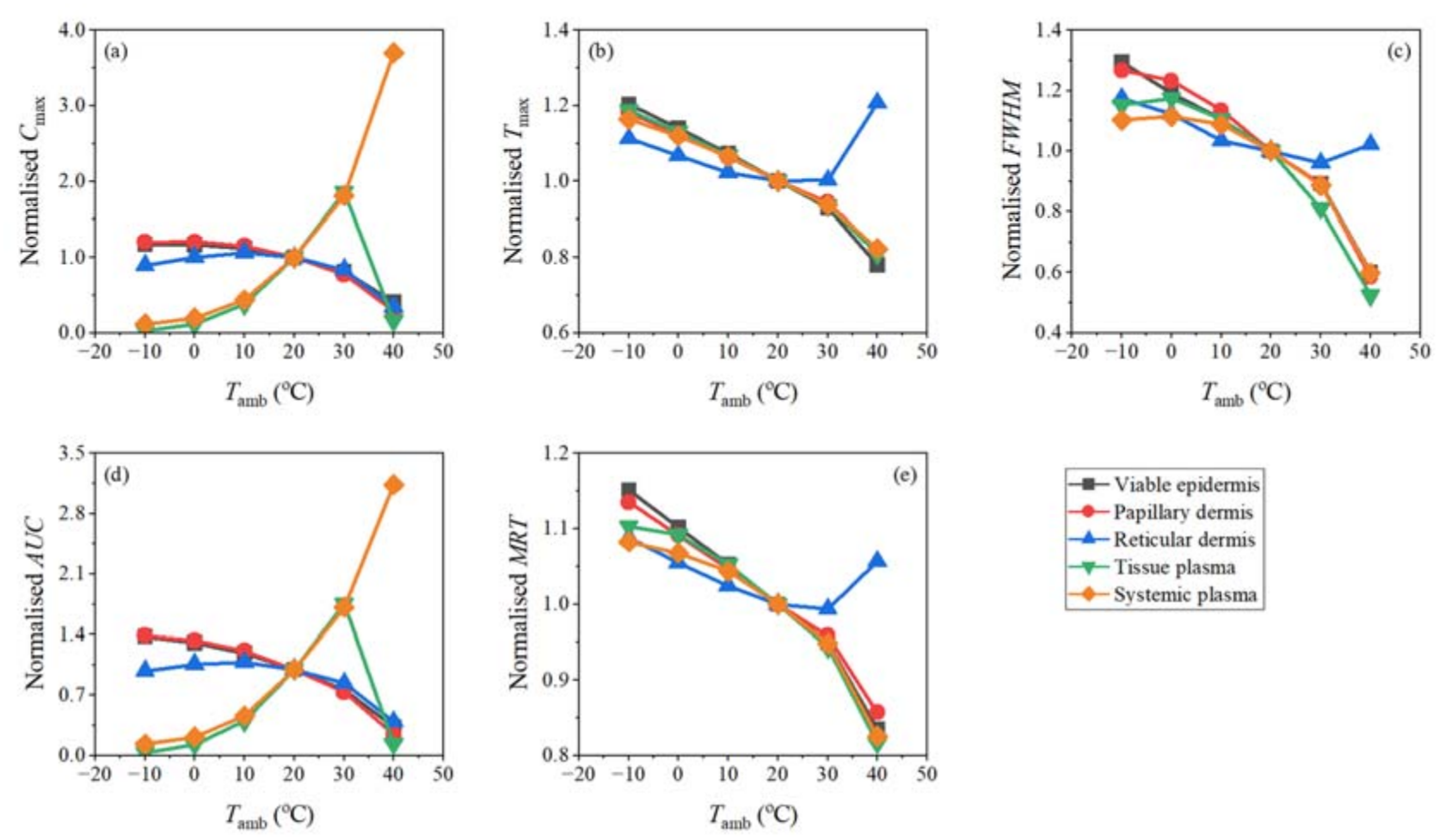
Sensitivity of pharmacokinetic parameters to ambient temperature. (a) concentration peak, (c) time to reach the peak concentration, (c) full width at half maximum, FWHM, (d) exposure to the drug, AUC, and (e) mean residence time, MRT. The indices in each compartment are normalised by the corresponding value at 20□, enabling the cross-comparisons

Figure 9(d) demonstrates that drug exposure within each compartment, quantified by the area under the concentration-time curve (AUC), exhibits temperature-dependent trends broadly similar to those observed for peak concentration. Similarly, the mean residence time (MRT) shown in **Figure 9(e)** follows temperature-dependent patterns comparable to those observed for *T* _*max*_. These similarities indicate that ambient temperature independently influences both the magnitude of drug exposure and the timescale of drug transport. Specifically, AUC and *C* _*max*_ primarily reflect overall drug availability and delivery efficiency, whereas *T*_*max*_ and MRT characterise transport kinetics and retention behaviour. Therefore, the consistent trends observed within these two parameter groups suggest that ambient temperature simultaneously affects both the amount of drug reaching the target region and the rate at which the drug accumulates and is cleared from the system.

## 4. Discussion

Ambient temperature, as one of the most common environmental factors encountered in daily life, can substantially alter the microneedle-assisted transdermal drug delivery. For the hydraulic microenvironment within the skin, although interstitial fluid flow is primarily confined to the superficial skin layers, its velocity increases markedly with ambient temperature. This behaviour is mainly driven by enhanced TEWL at elevated temperatures, which accelerates interstitial fluid transport from the papillary dermis through the viable epidermis towards the skin surface. As a result, convective drug transport is correspondingly enhanced. In addition, elevated ambient temperatures increase tissue pressure, thereby influencing fluid exchange among the blood circulation, skin tissue, and lymphatic system. This process subsequently alters dilution effects arising from fluid exchange as well as drug collection and clearance by the lymphatics.

The modelling results demonstrate that drug transport and accumulation within different skin layers and blood compartments exhibit distinct temperature-dependent behaviours. These differences arise from competition among multiple temperature-sensitive transport mechanisms and imply that targeted layer-specific therapy may require fundamentally different administration strategies. Specifically, free drug accumulation within the viable epidermis decreases with increasing ambient temperature. This behaviour is primarily caused by enhanced drug diffusivity at elevated temperatures, which promotes drug transport into deeper tissue layers. Consequently, reducing ambient temperature or employing drugs with lower diffusivity may improve delivery efficiency within this layer. Drug delivery within the papillary dermis also exhibits a negative correlation with ambient temperature, although the underlying mechanisms differ. In addition to enhanced diffusion into deeper tissue layers, elevated temperatures also promote drug transport into tissue plasma. Therefore, optimising delivery to the papillary dermis may require not only reduced ambient temperature but also therapeutic agents with lower vascular permeability. Drug transport behaviour within the reticular dermis is more complex. The elevated temperatures may reduce overall drug exposure within this layer; however, they simultaneously prolong drug residence time. Consequently, either increasing or decreasing ambient temperature may be advantageous depending on the specific therapeutic objective. In contrast, drug delivery into the systemic circulation is positively correlated with vascular permeability and blood perfusion rate, both of which increase with ambient temperature. Therefore, increasing ambient temperature or administering drugs under warmer environmental conditions can enhance systemic delivery and transport into distal tissues. Such strategies may be beneficial for diseases requiring systemic drug exposure. Importantly, this study focuses on the influence of ambient temperature at the skin surface. Such thermal modulation may be achieved either through environmental exposure, such as remaining in warmer or cooler conditions, or through local thermal regulation techniques, including heating pads, cooling therapy, or thermal irradiation.

In this study, conventional microneedles and nanocarriers are employed to investigate the influence of ambient temperature. With the rapid development of modern medicine, an increasing number of smart DDSs are being designed and fabricated, including thermally responsive microneedles [59] and nanocarriers [60]. These systems are capable of releasing drugs at temperature-dependent rates, thereby enabling more precise and controllable therapeutic administration. Although substantial progress has been achieved in the development of these advanced delivery systems in the laboratory, major challenges remain in their clinical translation, including incomplete understanding of transport mechanisms, optimisation of administration strategies, and inter-patient variability in therapeutic response. Numerical modelling possesses considerable potential to address these challenges owing to its quantitative predictive capability and mechanistic interpretability. By integrating drug transport physics, biomechanics, and pharmacokinetics, mathematical modelling can provide DDS-specific insights that support the rational design and optimisation of next-generation drug delivery platforms.

The present results further demonstrate that tissue pressure increases throughout the entire skin domain and exhibits a positive correlation with ambient temperature. Importantly, interstitial fluid originates primarily from plasma leakage from the vascular system into the tissue extracellular space and is subsequently collected by the lymphatic system. This circulation process is governed by effective pressure gradients among the blood circulation, local tissue, and lymphatic compartments. Therefore, temperature-induced elevation of tissue pressure is expected to influence this internal biological fluid circulation. According to the present simulations, the contribution of interstitial fluid flow to drug accumulation across skin layers remains several orders of magnitude smaller than that of other transport mechanisms, as demonstrated in **Figures 6** and **8**. Consequently, the temperature dependence of fluid exchange among the blood circulation, tissue, and lymphatic system is not explicitly investigated in the present study. Nevertheless, this internal fluid circulation is expected to play a more critical role in fundamental physiological processes, such as oxygen and nutrient transport, as well as metabolic waste removal. Further investigation of these coupled physiological transport processes, therefore, represents an important direction for future research.

To further investigate the back-diffusion of free drug into the microneedle region, diffusive transport across the microneedle–viable epidermis and microneedle–papillary dermis interfaces is examined. Across the investigated temperature range (−10 to 40 °C) and simulation duration (72 hours), free drug consistently diffuses from the viable epidermis into the microneedle region, indicating a persistently higher local concentration on the viable epidermis side of the interface. In contrast, diffusion across the microneedle–papillary dermis interface exhibits a temperature-dependent reversal. At sub-zero temperatures, free drug continuously diffuses from the papillary dermis into the microneedle region throughout the simulation. However, at 10, 20, 30 and 40 °C, the direction of diffusion reverses after approximately 1.49, 1.23, 0.95 and 0.61 hours, respectively, as the local free drug concentration in the papillary dermis falls below that in the microneedle region. This reversal is likely associated with the continued transport of free drug towards downstream compartments, including the reticular dermis and blood circulation. The earlier reversal at higher temperatures can be attributed to enhanced drug diffusion and transvascular permeability, which facilitate drug transport away from the papillary dermis. These findings highlight the dynamic nature of drug exchange between the microneedle region and surrounding skin tissues and its sensitivity to temperature.

The sensitivity of systemic drug exposure to vascular permeability is further investigated by varying the baseline permeability values for nanocarriers and free drug by factors of 0.1 and 10. The results shown in **Figure 10** demonstrate that systemic drug exposure generally increases with vascular permeability, although the magnitude of this effect varies considerably with ambient temperature. At lower temperatures, reducing vascular permeability produces relatively small absolute changes in systemic exposure, whereas increasing permeability substantially enhances systemic exposure. Conversely, at higher temperatures, the difference in systemic exposure between the baseline and tenfold higher permeability cases becomes less pronounced, while reducing permeability results in a greater absolute decrease in systemic exposure. This non-uniform sensitivity may be attributed to the interactions between transvascular transport and other processes governing drug distribution, including drug concentration across the vasculature wall, blood perfusion, drug release and plasma clearance. The relative contributions of these processes may vary with temperature and the evolving drug concentrations across different compartments. The reduced sensitivity to increasing permeability at higher temperatures also suggests that other transport processes may become increasingly important in limiting systemic drug exposure. These findings highlight the influence of vascular permeability on systemic drug delivery and the potential uncertainties associated with its parameterisation. As the permeability relationships employed in this study are based on experimental data involving tumour microvessels and erythrocyte membranes, further experimental investigations of normal skin microvascular permeability would be valuable for improving the quantitative reliability of the model predictions.

**Figure 10.**
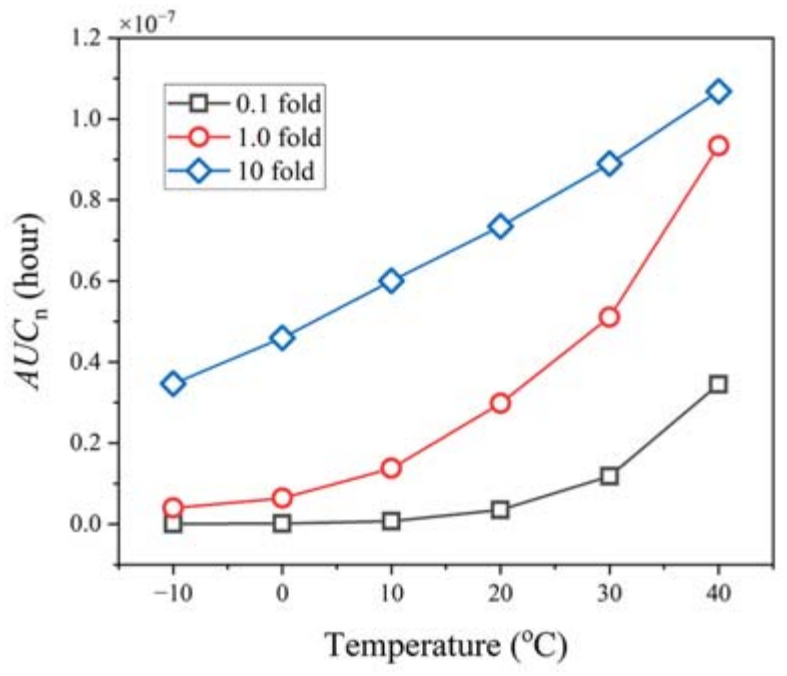
Sensitivity of plasma drug exposure (*AUC*_n_) to vascular permeability at different ambient temperatures. The drug concentration normalised by the initial drug concentration in the microneedle is used to calculated *AUC*_n_. The baseline vascular permeability values for nanocarriers and free drug are multiplied by factors of 0.1 and 10, while the remaining model parameters are unchanged.

To further identify the mechanisms governing temperature-dependent drug transport from the skin tissue into the systemic circulation, the contributions of blood perfusion, drug diffusivity and vascular permeability are independently investigated. The results in **Figure 11** demonstrate that the transvascular exchange rate of nanocarriers is relatively insensitive to the temperature dependence of these parameters across most of the investigated temperature range, with noticeable differences emerging only at 40 °C. In contrast, the exchange rate of free drug exhibits a greater sensitivity, particularly to the temperature dependence of vascular permeability. This influence is more pronounced at lower temperatures and gradually decreases with increasing temperature. Blood perfusion has a secondary influence, whereas temperature-dependent changes in drug diffusivity contribute relatively little to transvascular drug transport. These findings suggest that vascular permeability is the primary mechanism governing the predicted temperature-dependent transfer of free drug from the skin into the blood circulation, while blood perfusion also contributes to this process. The different responses of nanocarriers and free drug further highlight the complexity of their coupled transport and the importance of considering their distinct temperature-dependent behaviours when evaluating systemic drug delivery.

**Figure 11.**
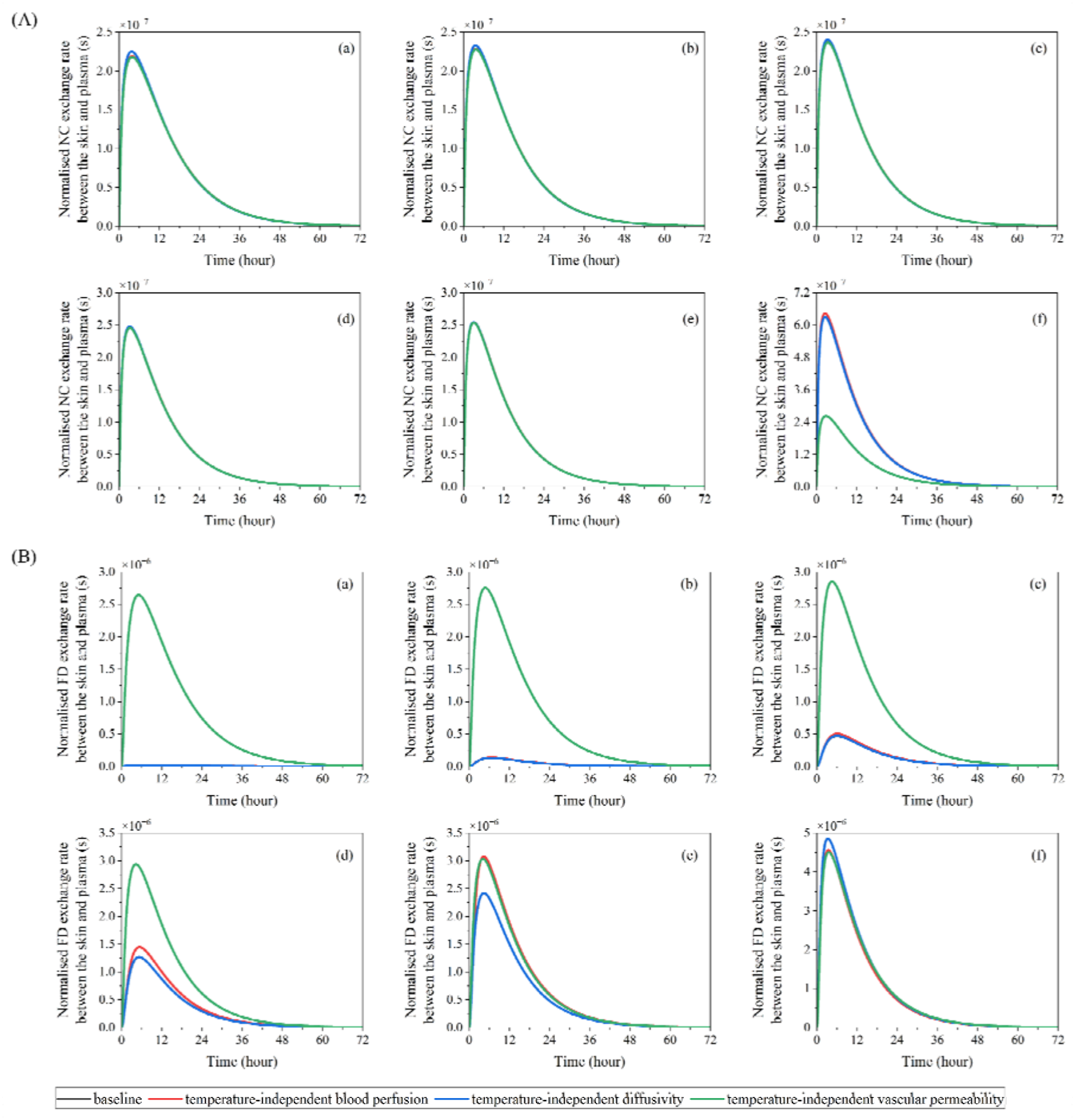
Effects of the temperature dependence of blood perfusion, drug diffusivity and vascular permeability on the transvascular exchange rates of (A) nanocarriers and (B) free drug at different ambient temperatures. The temperature dependence of each parameter is independently removed while retaining that of the remaining parameters. (a) -10□, (b) 0□, (c) 10□, (d) 20□, (e) 30□, and (f) 40□.

The model is developed to capture the essential processes governing transdermal drug delivery. The model-predicted drug concentrations are compared with experimental measurements [61] under identical delivery conditions in **Figure 12**, demonstrating good agreement and thereby supporting the validity of the modelling framework. The experimental study did not involve microneedle-mediated delivery, and therefore this comparison does not directly validate nanocarrier deposition from microneedles. Moreover, this comparison is conducted at a single temperature, primarily due to the lack of suitable experimental datasets for temperature-dependent transdermal drug delivery. To support the reliability of the thermal predictions, the bioheat transfer model and its associated parameters are adopted from established literature. Further experimental validation across different temperatures and microneedle-specific experimental data would be valuable to assess the model’s predictive capability under varying thermal conditions when suitable data become available. It should also be noted that the temperature intervals employed in this study may influence the predicted extrema and the corresponding temperatures at which these extrema occur. Further refinement of the temperature intervals may provide more accurate estimates of these values and their locations. However, such refinements are unlikely to substantially alter the overall temperature-dependent trends, while the additional improvements in estimating the extrema are expected to become progressively smaller. Furthermore, the use of representative model parameters together with lumped modelling approaches that simplify or neglect less dominant transport and delivery processes. The uncertainties in model parameters may also affect the magnitude and location of these extrema. Therefore, the present findings should be interpreted as qualitative results rather than clinically relevant predictions. Despite these simplifications, the framework is still able to provide sufficiently reliable cross-comparisons to identify the influence of key governing factors on drug delivery behaviour.

**Figure 12.**
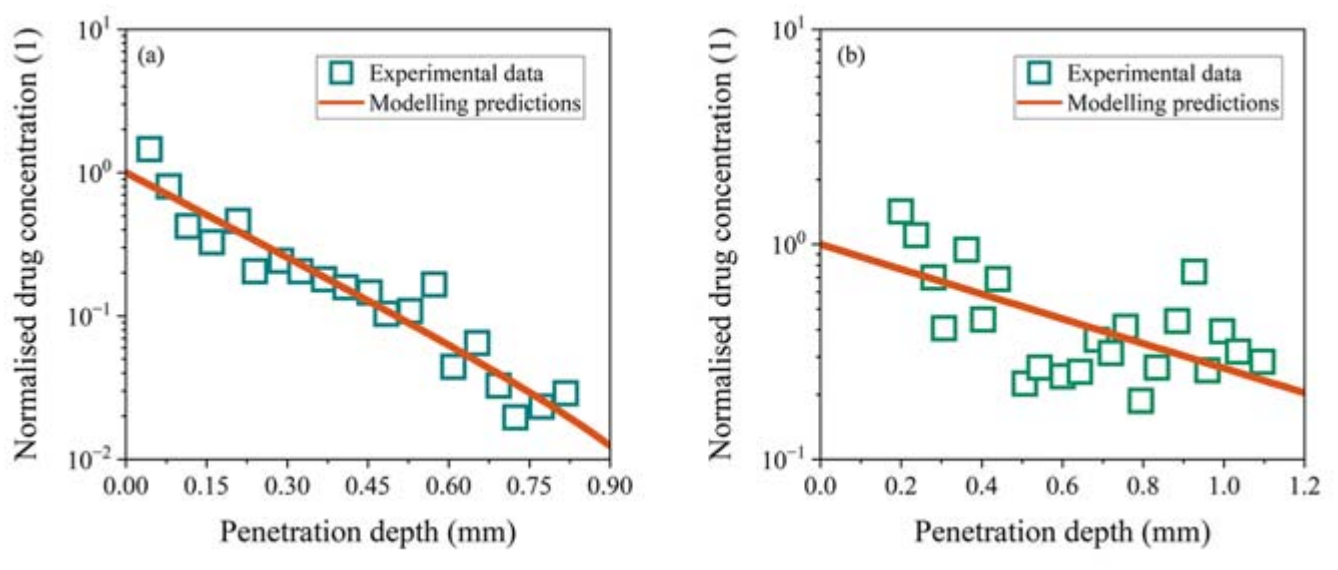
Model validation by comparison with experimental measurements. (a) Hydrocortisone, and (b) Retinoic Acid. Experimental data and model parameters, including the drug transport properties, are extracted from Ref [61].

Several assumptions and limitations should also be acknowledged. (1) In addition to ambient temperature, other environmental factors, including airflow velocity and relative humidity [53], can also influence TEWL, thereby further affecting microneedle-mediated drug delivery. Future studies should therefore investigate the combined effects of multiple environmental conditions in order to establish optimised administration strategies that can improve delivery performance under realistic application scenarios. (2) In the present study, doxorubicin is selected as a representative drug to provide a consistent basis for identifying the impact of ambient temperature. It is worth noting that the delivery outcomes can vary considerably depending on various drug properties; their impact has been systematically studied [27]. For the same reason, skin properties are assumed to remain constant. Although this assumption enables focused investigation of ambient temperature effects, skin characteristics, including layer thickness, vascular density, and vessel depth, vary substantially with anatomical location, patient age, and physiological condition. Examining the influence of these patient-specific and population-specific skin properties on drug delivery performance, therefore, represents an important future research direction. (3) Representative parameters are employed for the DDS investigated in this study. In practice, system characteristics, including microneedle geometry and material, nanocarrier size and composition, and drug physicochemical properties, can significantly influence delivery performance. The present study considers dissolvable microneedles that rapidly hydrate upon insertion into the skin, allowing the encapsulated nanocarriers to be progressively deposited into the surrounding tissue. This deposition process is influenced by polymer hydration, swelling and dissolution [62]. However, nanocarrier deposition does not necessarily require complete dissolution of the microneedles, as demonstrated by experimental studies reporting rapid particle deposition from dissolving microneedle systems [63]. Furthermore, time-dependent nanoparticle release from dissolving microneedles has been experimentally observed [64]. The first-order deposition model employed in this study therefore provides a phenomenological approximation of these coupled processes, rather than explicitly resolving their individual kinetics. Alternative kinetic models, including zero-order, Higuchi and Korsmeyer–Peppas models, have also been reported [65,66]. Moreover, alternative microneedle designs have been developed to achieve different release profiles, including sustained and layer-by-layer release [65,67]. These variations may alter nanocarrier deposition and subsequent drug transport. Therefore, further investigations of specific DDS formulations are needed to support the rational design and optimisation of drug delivery systems for improved therapeutic efficacy. (4) The skin surface temperature is assumed to remain equal to the prescribed ambient temperature throughout the simulation. This simplified boundary condition does not explicitly account for convective and radiative heat exchange between the skin and surrounding environment. Consequently, the predictions under extreme temperature conditions, particularly at −10 °C, should be interpreted with caution, as the model does not account for potential tissue freezing and the associated changes in tissue properties. Future studies incorporating more realistic thermal boundary conditions would be valuable for assessing temperature-dependent drug delivery under extreme environmental conditions.

## 5. Conclusions

This study systematically investigated the role of ambient temperature in microneedle-assisted transdermal delivery of drug nanocarriers using a mechanistic modelling framework. The results demonstrate that ambient temperature can substantially regulate the skin transport microenvironment. Specifically, elevated ambient temperature accelerates interstitial fluid flow within the viable epidermis and upper papillary dermis and simultaneously increases interstitial fluid pressure throughout the entire skin domain. The simulations further reveal that the response of drug delivery outcomes to ambient temperature differs markedly across skin and blood compartments owing to the competition among multiple transport mechanisms governing nanocarrier and free-drug kinetics. Within the viable epidermis and papillary dermis, increasing ambient temperature generally reduces drug accumulation, exposure, and residence time. This behaviour is primarily driven by enhanced diffusional transport into deeper tissue layers together with increased transvascular exchange into the blood circulation. In contrast, drug transport behaviour within the reticular dermis exhibits a more complex and nonlinear temperature dependence. Drug accumulation and exposure increase with ambient temperature until reaching their maxima, followed by a subsequent decline. Conversely, mean residence time exhibits the opposite trend, with its minimum possibly occurring at a different temperature. These distinct responses indicate a potential trade-off between maximising drug accumulation and optimising drug retention within the target tissue layer, suggesting that different therapeutic objectives may require different thermal administration conditions. The results additionally demonstrate that drug delivery into the systemic circulation can be substantially enhanced under elevated ambient temperatures due to increased vascular permeability and enhanced blood perfusion. This finding suggests that ambient temperature may influence systemic drug delivery and distribution in tissues distant from the administration site. Overall, this study highlights ambient temperature as an important factor influencing microneedle-mediated transdermal drug delivery. The mechanistic insights provided by the modelling framework contribute to a better understanding of temperature-dependent drug transport and may inform future experimental investigations and the design and evaluation of microneedle-based drug delivery systems.

## Data Availability

All data produced in the present study are available upon reasonable request to the authors

## Declaration

The authors have no relevant affiliations or financial involvement with any organization or entity with a financial interest in or financial conflict with the subject matter or materials discussed in the manuscript. This includes employment, consultancies, honoraria, stock ownership or options, expert testimony, grants or patents received or pending, or royalties.

## Data availability statement

Data available on request from the authors.

## References

[1] Y. Wu, A.R.J. Hutton, A.K. Pandya, V.B. Patravale, R.F. Donnelly, Microneedle and Polymeric Films: Delivery of Proteins, Peptides and Nucleic Acids, in: Drug Deliv. Target., Springer, 2023: pp. 93–111. 10.1007/164_2023_653.

[2] W. Ye, W. Wu, S. Peng, Z. Jiang, W. Wang, G. Wang, B. Yang, F. Jia, A. Lu, C. Lu, Microneedle Technology for Overcoming Biological Barriers: Advancing Biomacromolecular Delivery and Therapeutic Applications in Major Diseases, Research 8 (2025) 879. 10.34133/research.0879.

[3] M.R. Prausnitz, S. Mitragotri, R. Langer, Current status and future potential of transdermal drug delivery, Nat. Rev. Drug Discov. 3 (2004) 115–124. 10.1038/nrd1304.

[4] M.R. Prausnitz, Microneedles for transdermal drug delivery, Adv. Drug Deliv. Rev. 56 (2004) 581–587. 10.1016/j.addr.2003.10.023.

[5] L. Yang, Y. Yang, H. Chen, L. Mei, X. Zeng, Polymeric microneedle-mediated sustained release systems: Design strategies and promising applications for drug delivery, Asian J. Pharm. Sci. 17 (2022) 70–86. 10.1016/j.ajps.2021.07.002.

[6] Y. Wang, H. Liu, X. Yang, Z. Shi, J. Li, L. Xue, S. Liu, Y. Lei, A responsive hydrogel-based microneedle system for minimally invasive glucose monitoring, Smart Mater. Med. 4 (2023) 69–77. 10.1016/j.smaim.2022.07.006.

[7] J.W. Lee, J.-H. Park, M.R. Prausnitz, Dissolving microneedles for transdermal drug delivery, Biomaterials 29 (2008) 2113–2124. 10.1016/j.biomaterials.2007.12.048.

[8] M. Ou, J. Cao, R. Luo, B. Zhu, R. Miao, L. Yu, X. Wang, W. Li, Y. Fu, J. Zhang, Drug-loaded microneedle patches containing regulatory T cell-derived exosomes for psoriasis treatment, Acta Biomater. 198 (2025) 452–466. 10.1016/j.actbio.2025.04.015.

[9] L. Yang, Q. Liu, X. Wang, N. Gao, X. Li, H. Chen, L. Mei, X. Zeng, Actively separated microneedle patch for sustained-release of growth hormone to treat growth hormone deficiency, Acta Pharm. Sin. B 13 (2023) 344–358. 10.1016/j.apsb.2022.04.015.

[10] Y. Yang, Z. Li, P. Huang, J. Lin, J. Li, K. Shi, J. Lin, J. Hu, Z. Zhao, Y. Yu, Rapidly separating dissolving microneedles with sustained-release colchicine and stabilized uricase for simplified long-term gout management, Acta Pharm. Sin. B 13 (2023) 3454–3470. 10.1016/j.apsb.2023.02.011.

[11] B. Wang, J. Cao, J. Wu, Y. Zhao, Y. Zhang, F. Abendroth, C. Lin, L. Zhong, H. Yu, Y. Seow, Cardiac and skeletal muscle delivery of biotherapeutics with a blood vessel epicardial substance-targeting peptide, Biomaterials (2026) 123986. 10.1016/j.biomaterials.2026.123986.

[12] Y. Zhao, Y. Zhou, D. Yang, X. Gao, T. Wen, J. Fu, X. Wen, G. Quan, X. Pan, C. Wu, Intelligent and spatiotemporal drug release based on multifunctional nanoparticle-integrated dissolving microneedle system for synergetic chemo-photothermal therapy to eradicate melanoma, Acta Biomater. 135 (2021) 164–178. 10.1016/j.actbio.2021.09.009.

[13] Y.Y. Hao, Y. Yang, Q.Y. Li, X.P. Zhang, C.B. Shen, C. Zhang, Y. Cui, X.D. Guo, Effect of polymer microneedle pre-treatment on drug distributions in the skin in vivo, J. Drug Target. 28 (2020) 811–817. 10.1080/1061186X.2020.1757101.

[14] B. Benington, W. Zhan, Microneedle geometry modulates drug transport in transdermal delivery systems, J. Pharm. Sci. (2026) 104554. 10.1016/j.xphs.2026.104554.

[15] W. Shu, S. Kilroy, A.N. Annaidh, E.D. O’Cearbhaill, Multiphysics modelling of the impact of skin deformation and strain on microneedle-based transdermal therapeutic delivery, Acta Biomater. (2024). 10.1016/j.actbio.2024.12.053.

[16] T. Zhou, Y. Fu, K. Wu, Z. Zheng, X. Wen, G. Wang, S. Peng, X. Pan, C. Wu, Z. Huang, In vivo spatiotemporal fate of nanoparticle-incorporated dissolving microneedles: nanoparticle size effects, Drug Deliv. Transl. Res. (2026) 1–15. 10.1007/s13346-026-02206-6.

[17] C. Harkos, A.G. Hadjigeorgiou, C. Voutouri, A.S. Kumar, T. Stylianopoulos, R.K. Jain, Using mathematical modelling and AI to improve delivery and efficacy of therapies in cancer, Nat. Rev. Cancer 25 (2025) 324–340. 10.1038/s41568-025-00796-w.

[18] F.M. Kashkooli, A. Bhandari, B. Gu, M.C. Kolios, M. Kohandel, W. Zhan, Multiphysics modelling enhanced by imaging and artificial intelligence for personalised cancer nanomedicine: Foundations for clinical digital twins, J. Control. Release (2025) 114138. 10.1016/j.jconrel.2025.114138.

[19] W. Zhan, M. Alamer, X.Y. Xu, Computational modelling of drug delivery to solid tumour: Understanding the interplay between chemotherapeutics and biological system for optimised delivery systems, Adv. Drug Deliv. Rev. 132 (2018) 81–103. 10.1016/j.addr.2018.07.013.

[20] T. Bhuimali, Sarifuddin, P.K. Mandal, Metabolism and retention of verapamil dictate microneedle-based drug delivery: analytical and numerical study, Proc. A 480 (2024) 20240100. 10.1098/rspa.2024.0100.

[21] T. Bhuimali, Sarifuddin, P.K. Mandal, Modelling receptor-mediated endocytosis in hollow microneedle-based verapamil delivery through viscoelastic skin, Comput. Methods Biomech. Biomed. Engin. 29 (2025) 1–19. 10.1080/10255842.2025.2477223.

[22] P.R. Yadav, M.I. Nasiri, L.K. Vora, E. Larrañeta, R.F. Donnelly, S.K. Pattanayek, D.B. Das, Super-swelling hydrogel-forming microneedle based transdermal drug delivery: Mathematical modelling, simulation and experimental validation, Int. J. Pharm. 622 (2022) 121835. 10.1016/j.ijpharm.2022.121835.

[23] B. Newell, W. Zhan, Mathematical modelling of microneedle-mediated transdermal delivery of drug nanocarriers into skin tissue and circulatory system, J. Control. Release 360 (2023) 447–467. 10.1016/j.jconrel.2023.07.011.

[24] B. Benington, W. Zhan, Model-based analysis of nanocarrier-mediated transdermal drug delivery with coated microneedles, Eur. J. Pharm. Biopharm. (2026) 115158. 10.1016/j.ejpb.2026.115158.

[25] C. Wilhelm, F. Gazeau, J. Roger, J.N. Pons, J.-C. Bacri, Interaction of anionic superparamagnetic nanoparticles with cells: kinetic analyses of membrane adsorption and subsequent internalization, Langmuir 18 (2002) 8148–8155. 10.1021/la0257337.

[26] D.Y. Arifin, K.Y.T. Lee, C.-H. Wang, Chemotherapeutic drug transport to brain tumor, J. Control. Release 137 (2009) 203–210. 10.1016/j.jconrel.2009.04.013.

[27] N. Benbrook, W. Zhan, Mechanistic modelling of transdermal delivery dependence on drug properties, Pharm. Res. 43 (2026) 789–810. 10.1007/s11095-026-04027-1.

[28] Z.-J. Fu, Q. Xi, L. Ling, C.-Y. Cao, Numerical investigation on the effect of tumor on the thermal behavior inside the skin tissue, Int. J. Heat Mass Transf. 108 (2017) 1154–1163. 10.1016/j.ijheatmasstransfer.2016.11.109.

[29] X. Zhang, G. Chen, L. Cai, Y. Wang, L. Sun, Y. Zhao, Bioinspired pagoda-like microneedle patches with strong fixation and hemostasis capabilities, Chem. Eng. J. 414 (2021) 128905. 10.1016/j.cej.2021.128905.

[30] J.J. Calcutt, M.S. Roberts, Y.G. Anissimov, Predicting viable skin concentration: Modelling the subpapillary plexus, Pharm. Res. 39 (2022) 783–793. 10.1007/s11095-022-03215-z.

[31] L. Dean, Blood groups and red cell antigens, Bethesda (MD): National Center for Biotechnology Information (US), 2005.

[32] K.P. Davy, D.R. Seals, Total blood volume in healthy young and older men, J. Appl. Physiol. 76 (1994) 2059–2062. 10.1152/jappl.1994.76.5.2059.

[33] N. Tang, Z. Peng, R. Guo, M. An, X. Chen, X. Li, N. Yang, J. Zang, Thermal transport in soft PAAm hydrogels, Polymers (Basel). 9 (2017) 688. 10.3390/polym9120688.

[34] H. Kathuria, D. Lim, J. Cai, B.G. Chung, L. Kang, Microneedles with tunable dissolution rate, ACS Biomater. Sci. Eng. 6 (2020) 5061–5068. 10.1021/acsbiomaterials.0c00759.

[35] B. Shriky, M. Babenko, B.R. Whiteside, Dissolving and swelling hydrogel-based microneedles: an overview of their materials, fabrication, characterization methods, and challenges, Gels 9 (2023) 806. 10.3390/gels9100806.

[36] F. Yurt, M. Ince, S.G. Colak, K. Ocakoglu, O. Er, H.M. Soylu, C. Gunduz, C.B. Avci, C.C. Kurt, Investigation of in vitro PDT activities of zinc phthalocyanine immobilised TiO2 nanoparticles, Int. J. Pharm. 524 (2017) 467–474. 10.1016/j.ijpharm.2017.03.050.

[37] Q.Y. Bao, A.Y. Liu, Y. Ma, H. Chen, J. Hong, W. Bin Shen, C. Zhang, Y. Ding, The effect of oil-water partition coefficient on the distribution and cellular uptake of liposome-encapsulated gold nanoparticles, Colloids Surfaces B Biointerfaces 146 (2016) 475–481. 10.1016/j.colsurfb.2016.06.046.

[38] M. Azhdari, G. Rezazadeh, T. Ricken, R. Pathak, H.-M. Tautenhahn, F. Tautenhahn, S.M. Seyedpour, Temperature distribution in multi-layered skin tissue during laser irradiation considering epidermis sublayers: Virtual Element Method approach, Therm. Sci. Eng. Prog. 59 (2025) 103297. 10.1016/j.tsep.2025.103297.

[39] R. Oftadeh, M. Azadi, M. Donovan, J. Langer, I.-C. Liao, C. Ortiz, A.J. Grodzinsky, G.S. Luengo, Poroelastic behavior and water permeability of human skin at the nanoscale, PNAS Nexus 2 (2023) pgad240. 10.1093/pnasnexus/pgad240.

[40] L.T. Baxter, R.K. Jain, Transport of fluid and macromolecules in tumors. I. Role of interstitial pressure and convection, Microvasc. Res. 37 (1989) 77–104. 10.1016/0026-2862(89)90074-5.

[41] Y.-M.F. Goh, H.L. Kong, C.-H. Wang, Simulation of the delivery of doxorubicin to hepatoma, Pharm. Res. 18 (2001) 761–770. 10.1023/A:1011076110317.

[42] K. Kretsos, G.B. Kasting, Dermal capillary clearance: Physiology and modeling, Skin Pharmacol. Physiol. 18 (2005) 55–74. 10.1159/000083706.

[43] R.G. Thorne, C. Nicholson, In vivo diffusion analysis with quantum dots and dextrans predicts the width of brain extracellular space, Proc. Natl. Acad. Sci. 103 (2006) 5567–5572. 10.1073/pnas.0509425103.

[44] O. Degerstedt, P. O’Callaghan, A.L. Clavero, J. Gråsjö, O. Eriksson, E. Sjögren, P. Hansson, F. Heindryckx, J. Kreuger, H. Lennernäs, Quantitative imaging of doxorubicin diffusion and cellular uptake in biomimetic gels with human liver tumor cells, Drug Deliv. Transl. Res. 14 (2024) 970–983. 10.1007/s13346-023-01445-1.

[45] A. Bhandari, A. Bansal, A. Singh, N. Sinha, Numerical study of transport of anti-cancer drugs in heterogeneous vasculature of human brain tumors using DCE-MRI, ASME J. Biomech. Eng. 140 (2018) 051010. 10.1115/1.4038746.

[46] W. Zhan, C.-H. Wang, Convection enhanced delivery of liposome encapsulated doxorubicin for brain tumour therapy, J. Control. Release 285 (2018) 212–229. 10.1016/j.jconrel.2018.07.006.

[47] W. Zhan, X.Y. Xu, A mathematical model for thermosensitive liposomal delivery of doxorubicin to solid tumour, J. Drug Deliv. 2013 (2013) 172529. 10.1155/2013/172529.

[48] T.P. Formariz, V.H. V Sarmento, A.A. Silva-Junior, M. V Scarpa, C.V. Santilli, A.G. Oliveira, Doxorubicin biocompatible O/W microemulsion stabilized by mixed surfactant containing soya phosphatidylcholine, Colloids Surfaces B Biointerfaces 51 (2006) 54–61. 10.1016/j.colsurfb.2006.05.005.

[49] R.F. Greene, J.M. Collins, J.F. Jenkins, J.L. Speyer, C.E. Myers, Plasma pharmacokinetics of adriamycin and adriamycinol: implications for the design of in vitro experiments and treatment protocols, Cancer Res. 43 (1983) 3417–3421.

[50] V.P. Chauhan, T. Stylianopoulos, J.D. Martin, Z. PopoviÄ, O. Chen, W.S. Kamoun, M.G. Bawendi, D. Fukumura, R.K. Jain, Normalization of tumour blood vessels improves the delivery of nanomedicines in a size-dependent manner, Nat. Nanotechnol. 7 (2012) 383–388. 10.1038/nnano.2012.45.

[51] K. McLean, W. Zhan, Mathematical modelling of nanoparticle-mediated topical drug delivery to skin tissue, Int. J. Pharm. 611 (2022) 121322. 10.1016/j.ijpharm.2021.121322.

[52] T.D. LaCount, Q. Zhang, J. Hao, P. Ghosh, S.G. Raney, A. Talattof, G.B. Kasting, S.K. Li, Modeling temperature-dependent dermal absorption and clearance for transdermal and topical drug applications, AAPS J. 22 (2020) 70. 10.1208/s12248-020-00451-2.

[53] X. Li, R. Johnson, B. Weinstein, E. Wilder, E. Smith, G.B. Kasting, Dynamics of water transport and swelling in human stratum corneum, Chem. Eng. Sci. 138 (2015) 164–172. 10.1016/j.ces.2015.08.009.

[54] K. Grice, H. Sattar, M. Sharratt, H. Baker, Skin temperature and transepidermal water loss, J. Invest. Dermatol. 57 (1971) 108–110. 10.1111/1523-1747.ep12349617.

[55] W. Zhan, W. Gedroyc, X.Y. Xu, Towards a multiphysics modelling framework for thermosensitive liposomal drug delivery to solid tumour combined with focused ultrasound hyperthermia, Biophys. Reports 5 (2019) 43–59. 10.1007/s41048-019-0083-5.

[56] M. Duncan, W. Zhan, Image-based multiphysics modelling of thermosensitive liposome-mediated drug delivery to liver tumour under high-intensity focused ultrasound heating, Int. J. Heat Mass Transf. 251 (2025) 127419. 10.1016/j.ijheatmasstransfer.2025.127419.

[57] G. Kong, R.D. Braun, M.W. Dewhirst, Characterization of the effect of hyperthermia on nanoparticle extravasation from tumor vasculature, Cancer Res. 61 (2001) 3027–3032.

[58] M. Marin, A. Hobiny, I. Abbas, Finite element analysis of nonlinear bioheat model in skin tissue due to external thermal sources, Mathematics 9 (2021) 1459. 10.3390/math9131459.

[59] J.Y. Li, Y.H. Feng, Y.T. He, L.F. Hu, L. Liang, Z.Q. Zhao, B.Z. Chen, X.D. Guo, Thermosensitive hydrogel microneedles for controlled transdermal drug delivery, Acta Biomater. 153 (2022) 308–319. 10.1016/j.actbio.2022.08.061.

[60] P. Shao, B. Wang, Y. Wang, J. Li, Y. Zhang, The application of thermosensitive nanocarriers in controlled drug delivery, J. Nanomater. 2011 (2011) 389640. 10.1155/2011/389640.

[61] Y.G. Anissimov, M.S. Roberts, Modelling dermal drug distribution after topical application in human, Pharm. Res. 28 (2011) 2119–2129. 10.1007/s11095-011-0437-2.

[62] T.-M. Tuan-Mahmood, M.T.C. McCrudden, B.M. Torrisi, E. McAlister, M.J. Garland, T.R.R. Singh, R.F. Donnelly, Microneedles for intradermal and transdermal drug delivery, Eur. J. Pharm. Sci. 50 (2013) 623–637. 10.1016/j.ejps.2013.05.005.

[63] P.C. DeMuth, W.F. GarciaLJBeltran, M.L. AiLJLing, P.T. Hammond, D.J. Irvine, Composite dissolving microneedles for coordinated control of antigen and adjuvant delivery kinetics in transcutaneous vaccination, Adv. Funct. Mater. 23 (2013) 161–172. 10.1002/adfm.201201512.

[64] Y. Zhao, Q. Zhang, T. Hu, C. Kuwentrai, Y. Zhang, J.-D. Huang, Y. Kuang, C. Xu, Optimization of a dissolvable lipid nanoparticle microneedle formulation for mRNA delivery using design of experiments, ACS Appl. Mater. Interfaces 17 (2025) 41597. 10.1021/acsami.5c05528.

[65] T. Huo, L. Zhou, X. Bian, Y. Wen, Advancing microneedle technology for multiple distinct target organs drug delivery through 3D printing: a comprehensive review, Adv. Compos. Hybrid Mater. 8 (2025) 266. 10.1007/s42114-025-01336-8.

[66] X. Hong, L. Wei, F. Wu, Z. Wu, L. Chen, Z. Liu, W. Yuan, Dissolving and biodegradable microneedle technologies for transdermal sustained delivery of drug and vaccine, Drug Des. Devel. Ther. (2013) 945–952. 10.2147/DDDT.S44401.

[67] Z. Sartawi, C. Blackshields, W. Faisal, Dissolving microneedles: applications and growing therapeutic potential, J. Control. Release 348 (2022) 186–205. 10.1016/j.jconrel.2022.05.045.

